# Competition for susceptible contacts generates superspreading among identical hosts

**DOI:** 10.64898/2026.12.10.26370083

**Authors:** Benjamin M. Althouse, Justin Lessler, Nicholas G. Reich, Derek A. T. Cummings

**Author notes:** corresponding author: Benjamin M. Althouse. These authors contributed equally to this work (Benjamin M. Althouse, Justin Lessler, Derek A. T. Cummings). **Interactive companion.** Explore how two infectious people can compete for the same susceptible contact. Change the contacts in a simulated network and follow who infects whom at https://althouse.io/superspreading.

## Abstract

For many infectious diseases a small fraction of cases causes most transmission ^1–6^. This overdispersion is often attributed to differences in infectiousness or numbers of contacts ^7–9^. Here we show how it can also arise when infectious people compete for the same susceptible contacts ^10–12^. We assembled 120 published outbreaks of 19 pathogens ^13^. In the 46 outbreaks with estimable trends, the dispersion parameter *k* of recorded secondary cases fell by about 15% per generation as successive generations were pooled (95% confidence interval 9–21%). Smaller *k* indicates more variation at a given mean. In simulations, identical hosts on synthetic and observed contact networks generated a similar decline. The effect persisted with overlapping generations and changing contacts. Offspring counts were more dispersed on the network than in a control with the same contact and infectious-period distributions in which every contact was susceptible. In successive outbreaks on the same network, the people who infected the most contacts often differed. Immunizing a fixed number of previously infected people prevented more infections when they were chosen by number of contacts than by past transmission. Realized offspring counts alone reveal little about which individuals will transmit most in a future outbreak.

---

Superspreading is among the most consistent features of directly transmitted infections. A minority of cases generated most transmission of SARS ^1^, Ebola ^2^ and COVID-19^3;14^, and unobserved infections contribute disproportionately to the transmission of dengue ^15^ and pertussis ^16;17^; the same pattern appears as the 20/80 rule for vector-borne and macroparasitic infections ^5^ and as core groups for sexually transmitted infections ^6^. Lloyd-Smith and colleagues formalized this pattern as variation in the individual reproductive number *ν*, the expected number of secondary cases caused by an infected individual, and showed that offspring counts from contact tracing are well described by a negative binomial distribution with a small dispersion parameter *k* ^7^. This framework has shaped how outbreaks are modelled, forecasted and controlled ^3;8;18^. A small *k* (greater overdispersion at a given mean) is widely interpreted as evidence of biological or behavioural differences between hosts ^8;9;19^.

Offspring counts, however, are not a direct measurement of a host’s intrinsic transmissibility. They record how many people a case actually infected, which depends on how many of its contacts were still susceptible when it became infectious and on whether other infectious people reached those contacts first. Branching-process models of *ν* assume an effectively unlimited pool of susceptible contacts. On a finite network, contacts can be shared. Each new infection removes a susceptible neighbour from the people connected to that person ^10;11;20;21^. Heterogeneity in the number of people infected therefore arises over time even in simple network structures, through competition for susceptible contacts (Box 1).

## Box 1

**Competition for susceptibles among identical hosts**

Every individual in the lattice has four contacts and the same infectiousness, and infectious individuals infect susceptible contacts with probability one. (a) A single infectious individual has four susceptible contacts and causes four infections. (b) Each of the four generation-1 cases has three susceptible contacts, two of which are shared with another infectious case; dividing shared contacts equally gives each an expected 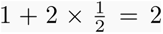 infections (in general, a contact shared by *n* infectious cases contributes 1*/n* to each). (c) In generation 2, expected offspring are 2 or 1 depending on position, and in any realization a case may infect three contacts or none. Offspring become heterogeneous although contacts, infectiousness and susceptibility are identical.

**Box 1 Figure.**
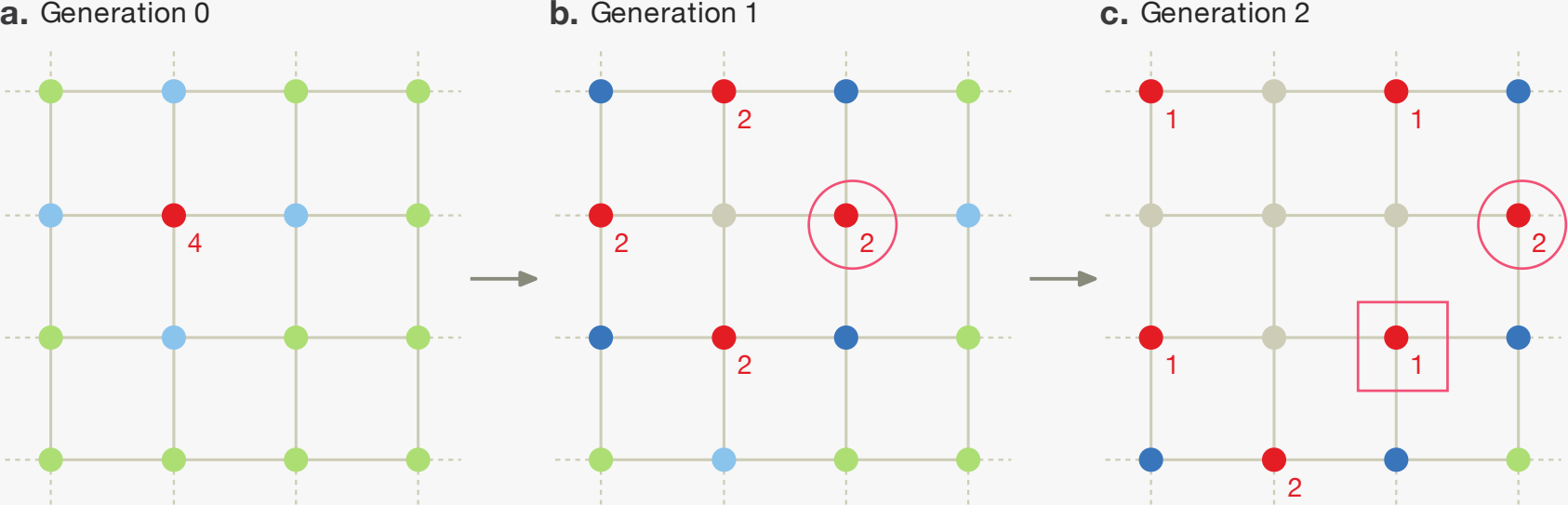
Competition for susceptibles. (a) Generation 0, (b) generation 1 and (c) generation 2 of an outbreak on a lattice. Red, infectious; green, susceptible and not in contact with an infectious individual; light blue, susceptible contact of one infectious individual; dark blue, susceptible contact of two infectious individuals; grey, recovered. Numbers give expected secondary infections. Circled, a case that may infect three contacts; boxed, a case that may infect none.

A case surrounded by susceptible people with no other infectious contacts can infect them all; an otherwise identical case whose contacts have already been infected, or are shared with other infectors, infects few or none.

Here we test whether this endogenous heterogeneity is an important source of the variation seen in transmission. We assembled generation and offspring counts from 120 published outbreaks and tested how cumulative dispersion changed as successive generations were added. We then show that identical hosts on synthetic and empirical contact networks generate the same pattern and that it persists under realistic transmission. Competition separates the dispersion of offspring from the dispersion of contacts. It also weakens the link between the number of susceptible contacts a case has and the number it infects, and limits what observed superspreading can tell us about whom to target.

## Cumulative offspring dispersion increases across generations of published outbreaks

We assembled transmission trees from OutbreakTrees ^13^, contact-tracing series analysed in earlier work ^7^, and additional published reconstructions. After reconciling source records, the primary analysis included 5,995 cases from 120 outbreaks of 19 pathogens (Methods). Generation zero denotes the earliest reported generation in each outbreak. We estimated *k* for the cases in one generation (within-generation *k*) and for the cases pooled from generation zero through that generation (cumulative *k*).

For example, cumulative *k* through generation two uses the offspring counts of cases in generations zero, one and two (Fig. 1, Supplementary Fig. S1).

**Figure 1.**
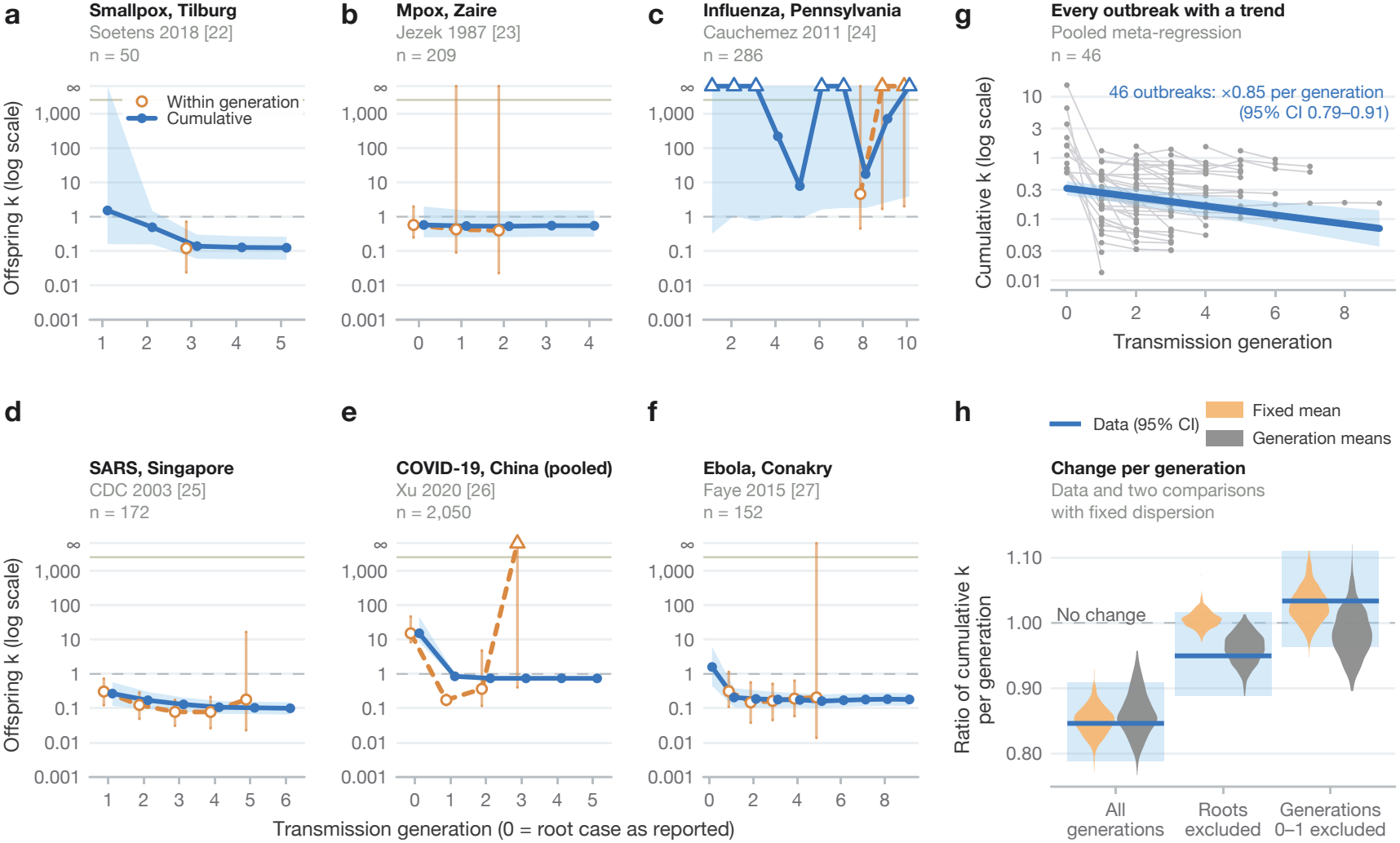
Offspring dispersion across generations in published outbreaks. (a–f) Within-generation *k* (orange, open points, at least 10 cases) and cumulative *k* (blue, filled points, generations 0–10) for smallpox in Tilburg ^22^, mpox in Zaire ^23^, influenza in Pennsylvania ^24^, SARS in Singapore ^25^, COVID-19 in mainland China ^26^ and Ebola in Conakry ^27^. Panels a, c, d and f use OutbreakTrees ^13^. Generation zero is the earliest reported generation. Lower *k* indicates greater overdispersion. Triangles and *∞* mark boundary fits or unbounded upper limits. (g) Cumulative *k* for 46 outbreaks with at least two finite estimates and intervals (grey), with the pooled meta-regression (blue). (h) Observed ratios per generation for all cases and after removing early-generation cases, compared with simulations with fixed dispersion and either constant outbreak means (orange) or generation-specific means (grey). In (a–f), bars are 95% profile-likelihood intervals. In (g, h), blue bands show outbreak-clustered 95% confidence intervals. The violins in (h) show simulated point estimates.

Across the 46 outbreaks with estimable cumulative *k* in at least two generations, each additional generation multiplied cumulative *k* by 0.85 (95% CI 0.79–0.91, *P* = 2.3 *×* 10*^−^*^5^). Estimates were similar when the pooled mainland China dataset was omitted (0.85) or the analysis stopped at generation five (0.81). Within-generation *k* was 5.4 (95% CI 4.3–6.9) among roots and 0.21–0.32 in generations one to four (Supplementary Fig. S2a). Contact tracing in Japan also found lower within-generation *k* in later generations of SARS-CoV-2 transmission. Later cases more often had no recorded secondary infections ^28^.

Root ascertainment and changes in mean offspring both affect the pooled distribution. Of 1,179 roots, 1,065 had recorded offspring. Mean offspring fell from 2.3 among roots to 0.4 in subsequent generations. After we removed the root cases and refitted each cumulative distribution, the ratio per generation was 0.95 (95% CI 0.89–1.02). With dispersion held fixed within each outbreak, 0 of 500 simulated datasets gave a decline at least this steep when later generations shared one mean, compared with 157 of 500 when each generation had its observed mean (Fig. 1h). The latter comparison also preserves the zeros in the last recorded generations. The empirical decline in cumulative *k* is compatible with changing observed means. Incomplete observation of onward transmission and actual depletion of susceptible contacts can both contribute to those means.

### Competition generates overdispersion among identical hosts

We asked whether competition for susceptible contacts could produce the observed direction of change. To isolate this effect, we simulated outbreaks among identical hosts on networks with regular (every host has the same number of contacts), Poisson (Erdős–Rényi) and negative binomial degree distributions ^29–31^. In the simplest case each infectious host infects every susceptible contact in non-overlapping generations; a susceptible person in contact with several infectious hosts is infected by one of them, chosen at random. Transmission to an available contact is certain in this model. Variation in offspring comes from the network and from which case is credited when contacts are shared.

Early transmission followed the branching-process expectation, that is, as if the pool of susceptible people were unlimited, but dispersion increased sharply within three or four generations as susceptible contacts were depleted (Fig. 2).

**Figure 2.**
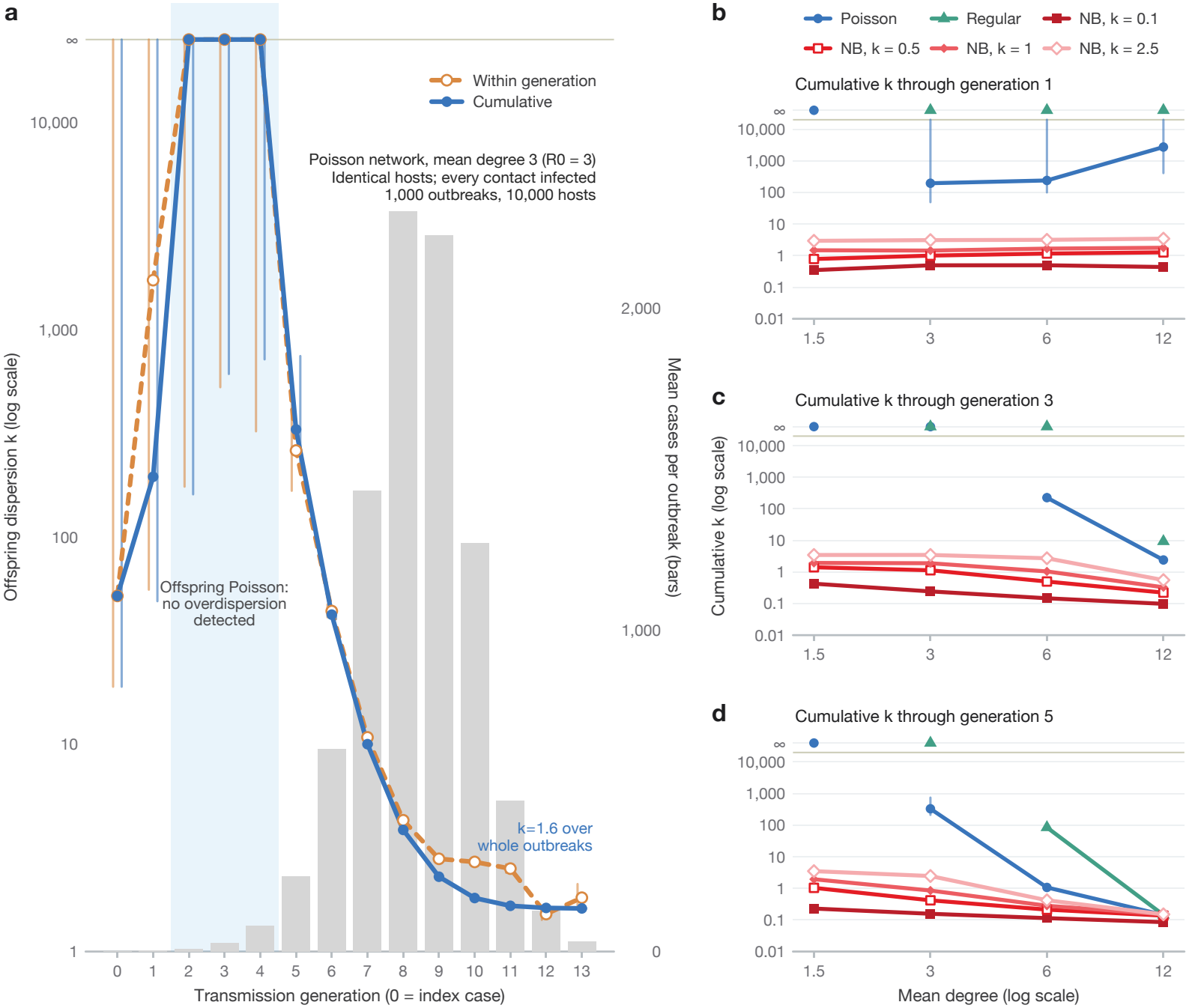
Competition generates overdispersion among identical hosts. (a) Cases per generation (bars) and offspring *k* within (orange) and up to (blue) each generation on Poisson networks of 10,000 hosts with mean degree 3 (1000 outbreaks; shown through the last generation with at least 1% of the peak case count). (b–d) Cumulative *k* through generations 1, 3 and 5 against mean degree for regular, Poisson and negative binomial networks. Each susceptible person with an infectious contact is infected once, so all variation in offspring counts arises from network structure and competition, and *R*_0_ equals the mean excess degree (3 in a; other networks, Supplementary Table S4). Bars and bands, 95% profile-likelihood intervals; points on the *∞* lines, fits at the Poisson boundary (no overdispersion detected).

In outbreaks on Poisson networks of 10,000 hosts with mean degree 3, the offspring counts of cases pooled from generation zero through five were close to Poisson (cumulative *k* = 330.3), but cumulative *k* fell to 3.9 through generation 8 and to 1.6 over whole outbreaks; within generation 8 alone, *k* = 4.3. The same pattern occurred on regular networks, in which every host has the same number of contacts, and was stronger at higher mean degree. The early offspring distribution can be predicted exactly from the network’s degree distribution ^29^. An index case’s offspring follow the degree distribution, but a case infected through a contact is more likely to be well connected, and its offspring follow the excess-degree distribution, the number of its contacts other than its infector. On negative binomial networks with degree dispersion *k_d_* this has dispersion *k_d_* + 1, and on regular networks it is underdispersed (Methods). In the 10,000-host simulation grid, generation-one offspring on networks with mean degree 6 and degree dispersion 0.5 gave *k* = 1.48 (95% CI 1.42–1.53), compared with 1.5 predicted. At mean degree 12, generation-two *k* was 0.62. Separate 5,000-host exploratory runs examined the early-generation predictions and the effect of assigning an infection at random among successful infectors (Supplementary Figs S3 and S4).

### Empirical school contact networks

We next simulated outbreaks on contact networks recorded with wearable proximity sensors in an elementary, a middle and a high school ^32^. Close-range contacts gave networks of 231, 252, 195 students and staff with 6.7–7.1 contacts per person, strong clustering (0.34–0.57) and moderately heterogeneous degree (dispersion 1.4–3.3). A nominal network basic reproduction number of 3 required a per-contact transmission probability of 26–35%, close to secondary attack rates observed for respiratory infections; because the formula ignores clustering, generation-1 cases infected 1.6–2.4 others on average.

Among identical hosts on these observed contact structures, cumulative offspring *k* fell from 1.1–1.9 through generation 1 to 0.8–1.0 through generation 5 and 0.7–0.9 through generation 8, well below the dispersion of the contacts themselves (Fig. 3, Supplementary Fig. S5); 9–40% of each school (10–40% of those with at least one contact) was infected.

**Figure 3.**
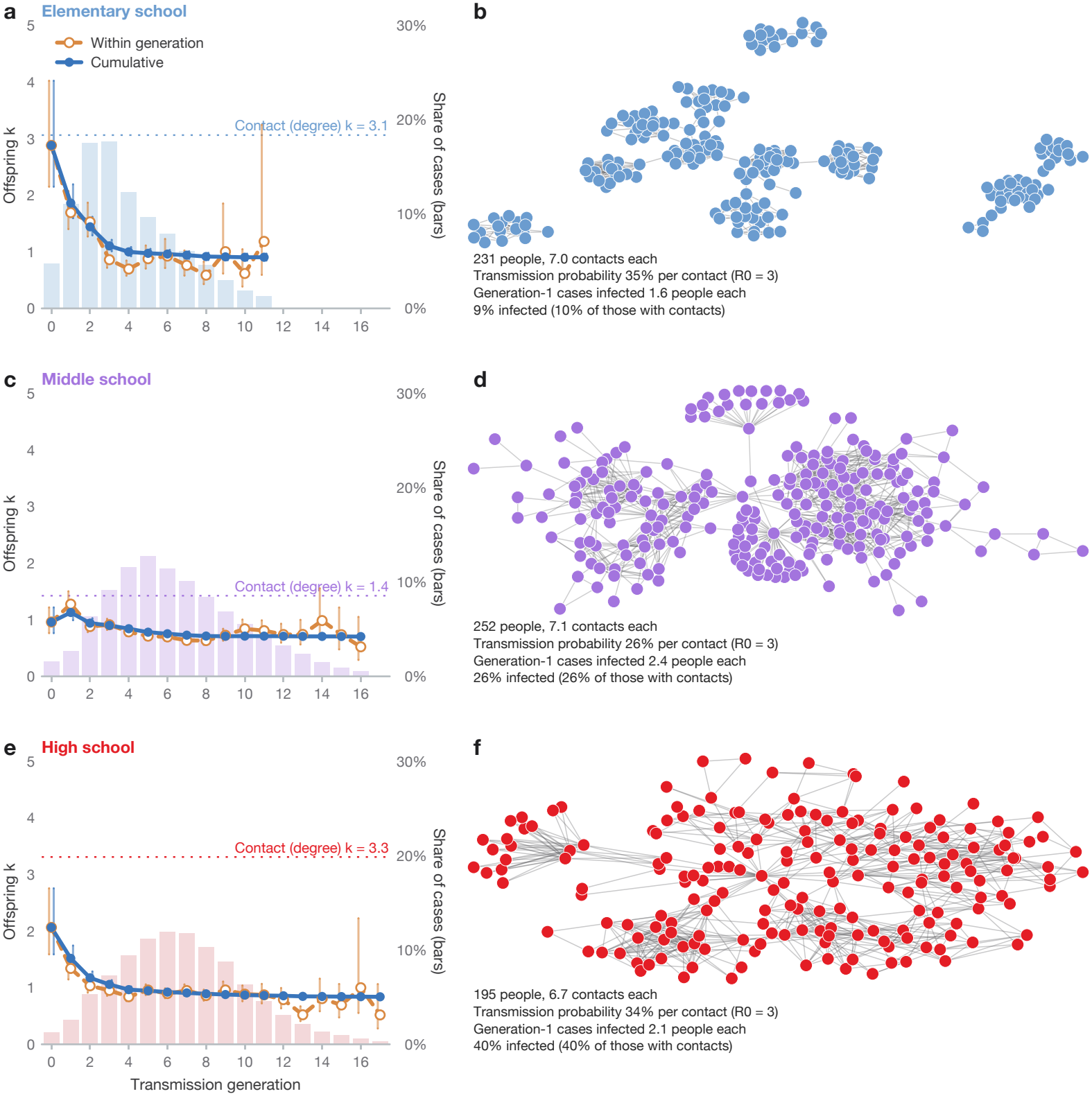
Offspring dispersion increases across generations on empirical school contact networks. (a, c, e) Offspring *k* within (orange) and up to (blue) each generation (95% profile-likelihood intervals; generations with at least 100 cases) in an elementary, a middle and a high school, from the continuous-time model with per-contact transmission set for a nominal *R*_0_ of 3. Bars, share of cases per generation (right axis); dotted line, degree dispersion of the school’s contact network. (b, d, f) Recorded contacts among people with at least one contact (people without contacts are simulated but not drawn), with the school’s size, contacts per person, per-contact transmission, mean number infected by generation-1 cases and attack rate. Among people with recorded contacts, the elementary school has five connected components (138, 30, 17, 16 and 14 people). The middle and high schools each have one.

### Contact tracing misestimates underlying heterogeneity

For randomly chosen index cases, variation in how many people they infect reflects variation in how many contacts they have (*k* = *k_d_*, thin dashed line in Fig. 4).

**Figure 4.**
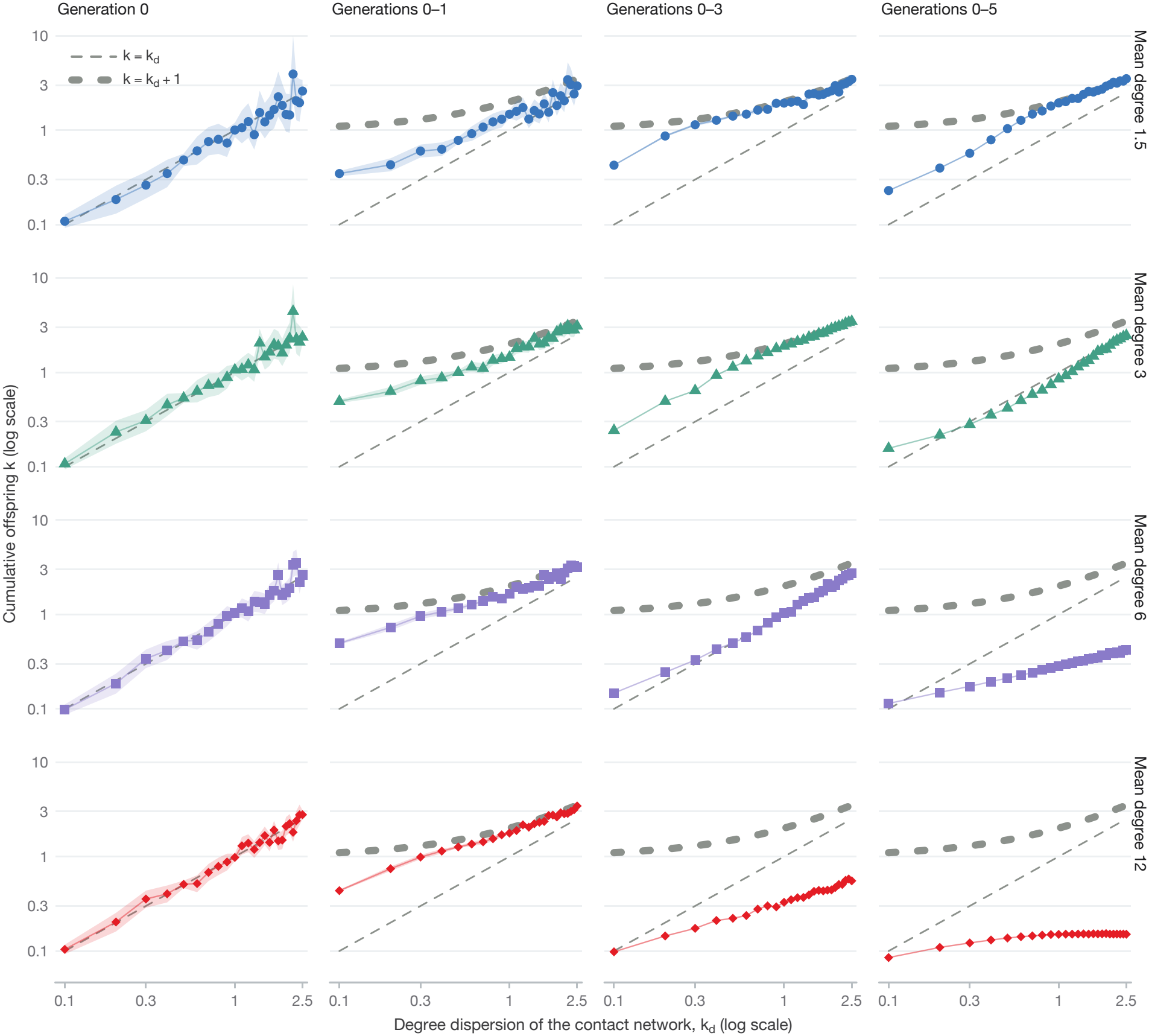
Offspring dispersion departs from the dispersion of contacts as outbreaks progress. Cumulative offspring *k* against the degree dispersion *k_d_* of negative binomial networks with mean degree 1.5, 3, 6 and 12 (rows), through generations 0, 1, 3 and 5 (columns), in the discrete-generation model with transmission probability one (points, networks with *k_d_* from 0.1 to 2.5 in steps of 0.1; bands, 95% profile-likelihood intervals). Thin dashed line, expected *k* = *k_d_* for index cases; thick dashed line, expected *k* = *k_d_* + 1 for cases infected through a contact before susceptible contacts are depleted (Methods).

Cases infected through a contact are more likely to have many contacts ^21;33–35^, and one of those contacts is the person who infected them. On the negative binomial networks, this gives an early-outbreak benchmark of *k* = *k_d_* + 1 for those cases (thick dashed line). As susceptible contacts are depleted and cases compete for those who remain, cumulative *k* can fall below *k_d_*, meaning onward transmission is more concentrated among a few cases than contact counts alone would predict. Through generation 5 on networks with mean degree 12, the ratio of offspring *k* to degree dispersion fell from 0.85 at *k_d_* = 0.1 to 0.06 at *k_d_* = 2.5. In a separate 500-host validation run, estimates based only on cases with offspring departed from degree dispersion in the same direction as the full-sample estimates in 36 of 47 settings (Supplementary Table S3). Contact-tracing estimates of *k* describe realized transmission correctly, but they mix heterogeneity in hosts with heterogeneity created by the epidemic.

This mixing makes the two sources of heterogeneity hard to distinguish from *k* alone. Identical hosts on a Poisson contact network with mean degree 8 and a transmission probability of 30% had a dispersion parameter of *k* = 2.5 (95% CI 2.5–2.6) for offspring counts pooled through generation 8, close to the 2.0 produced over the same generations by a branching process in which infectiousness varies between hosts with intrinsic *k* = 2 (Supplementary Fig. S6). The mean offspring counts distinguish these examples (1.65 on the network and 2.40 in the branching process). Contact-tracing records that include susceptible contacts who escaped infection would further distinguish a lack of opportunity from a failure to transmit. With strong intrinsic variation (*k*_int_ = 0.2), offspring on the network were less overdispersed than intrinsic infectiousness (*k* = 0.30), because the most infectious hosts run out of susceptible contacts. A value of *k* estimated from contact tracing is therefore consistent with very different mixtures of intrinsic and endogenous heterogeneity.

### Secondary cases poorly reflect susceptible contacts

In the discrete model with transmission probability one, we counted each case’s susceptible neighbours immediately before its generation transmitted (Fig. 5a).

**Figure 5.**
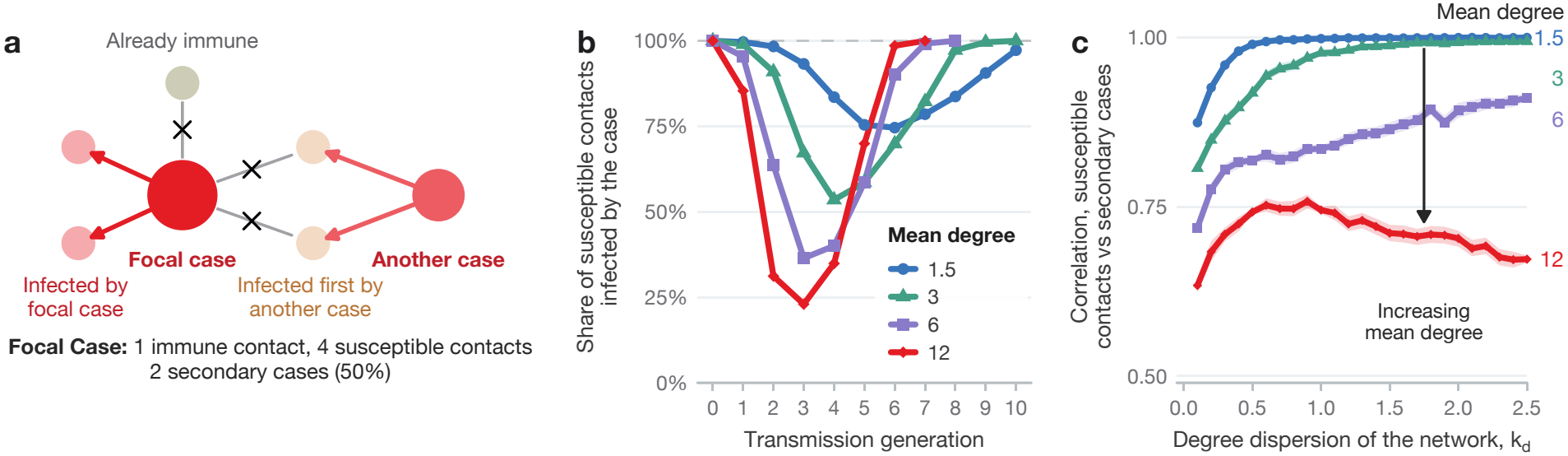
Secondary cases poorly reflect susceptible contacts. (a) A case’s susceptible contacts when it becomes infectious are the most it could infect; its secondary cases are the number it does infect. Contacts already immune are not susceptible contacts; susceptible contacts infected first by another case are lost to competition. (b) Share of cases’ susceptible contacts that they infected, by transmission generation, on negative binomial networks with degree dispersion 0.5 and mean degree 1.5, 3, 6 and 12 (generations with at least 100 cases). Every susceptible contact is infected in this model, so the remainder were infected by competing cases. (c) Pearson correlation between a case’s number of susceptible contacts and its number of secondary cases among cases in generations 0–3, against degree dispersion, for mean degree 1.5, 3, 6 and 12 (bands, 95% bootstrap intervals over outbreaks). Discrete-generation model, 10,000 hosts. Panel b uses 1000 outbreaks per condition. Panel c uses 1,000 at degree dispersion 0.1, 0.5, 1 and 2.5 and 200 at the other settings.

A case with no susceptible neighbours had no opportunity to transmit. If two cases shared a susceptible neighbour, each could have infected that person in the other’s absence, but only one received credit. Pooling generations zero to three on networks with degree dispersion 0.5, cases infected 95% of their susceptible contacts at mean degree 1.5 and 28% at mean degree 12. The remaining contacts were infected by other cases (generation-specific shares in Fig. 5b). The correlation between a case’s number of susceptible contacts and the number it infected was high when networks were sparse and degrees homogeneous, but fell to 0.63 at high mean degree and strong degree heterogeneity (Fig. 5c).

### Competition persists under realistic transmission and limits targeting

Infecting every contact is an extreme assumption, so we repeated the analysis with a continuous-time model in which infectiousness is spread over a gamma-distributed infectious period, generations overlap and each infectious–susceptible pair transmits with a probability giving secondary attack rates of 25–30%, typical of household transmission of respiratory viruses ^36^ (Methods). With 6–10 contacts per person, these settings give basic reproduction numbers of 1.5–3.0 on Poisson networks. A variable infectious period by itself makes offspring overdispersed, because cases infectious for longer infect more of their contacts, so we compared each network with a control without competition in which every case has the same distribution of contacts and of infectious periods but all of its contacts are susceptible (Methods).

On Poisson networks with mean degree 8 and a transmission probability of 30%, in the 200 independent network outbreaks of Fig. 6a, cumulative *k* through generation 8 was 2.5 among identical hosts on the network and 3.1 without competition, and 28% of cases infected nobody, against 18% without competition (Fig. 6a).

**Figure 6.**
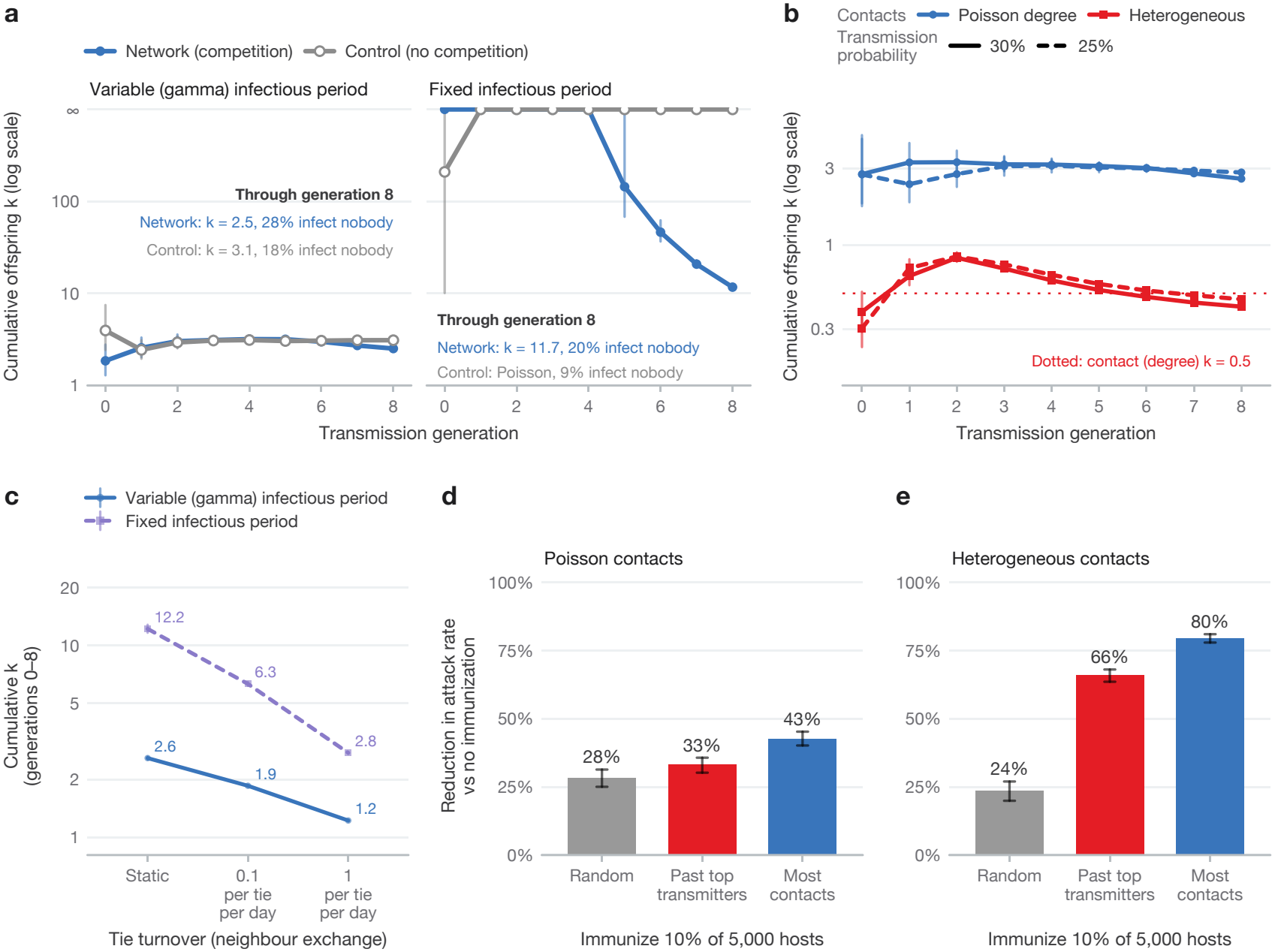
Overdispersion persists under realistic transmission. Continuous-time model (overlapping generations; gamma-distributed latent and infectious periods) on networks of 10,000 hosts with mean degree 8 and per-contact transmission probability 30% unless stated. (a) Cumulative *k* by generation for identical hosts on a Poisson network (blue) and a no-competition control with the same contacts and infectious periods but every contact susceptible (grey), with gamma-distributed (left) or fixed (right) infectious periods; labels, *k* through generation 8 and the percentage of cases infecting nobody. (b) Cumulative *k* on Poisson and negative binomial (degree dispersion 0.5; dotted line) networks at transmission probabilities of 25% and 30%. (c) Cumulative *k* through generation 8 on Poisson networks whose ties turn over by neighbour exchange, with gamma-distributed or fixed infectious periods. (d, e) Reduction in the attack rate of a new outbreak, relative to no immunization, when 10% of hosts are immunized at random, as the past top transmitters (most secondary cases in a previous outbreak on the same network) or by number of contacts, on Poisson (d) and negative binomial (e; degree dispersion 0.5) networks of 5,000 hosts (other strategies, Supplementary Fig. S9a). Bars, 95% profile-likelihood (a–c) or bootstrap intervals over networks (d, e).

With an infectious period of fixed length, offspring without competition were Poisson, whereas on the network *k* was 11.7: all of that overdispersion came from depletion of and competition for susceptible contacts. On heterogeneous networks with degree dispersion 0.5, offspring *k* fell from 0.64 through generation 1 to 0.41 through generation 8, 0.83 times the dispersion of the contacts themselves (Fig. 6b). Changing contacts strengthened the effect. In neighbour exchange ^37^, pairs of ties swap partners so that every person keeps the same number of contacts; at a nominal rate of one exchange per tie per day, the average tie lasts approximately one day. In a separate experiment using 20 graphs and ten outbreaks per graph, cumulative *k* through generation 8 at this rate was 1.2, against 2.6 on static networks, and 2.8 against 12.2 with a fixed infectious period (Fig. 6c, Supplementary Fig. S7a,c): turnover brings new susceptible contacts to some infectious people and not others. Clustering acted differently from contact heterogeneity ^38;39^: on small-world networks, which have nearly uniform degree, high clustering gave less overdispersed offspring than unclustered networks (cumulative *k* 2.4 versus 1.5 through generation 10 at mean degree 10; Supplementary Fig. S8), so the endogenous overdispersion we report does not depend on clustering. Overdispersion also emerged in separate discrete-generation simulations on Poisson networks of 20,000 hosts with a mean of 12 contacts per person and a 20% per-contact transmission probability (Supplementary Fig. S16).

Identification of superspreaders often aims to target public health interventions at these people. For this strategy to work, superspreaders must be identifiable and must reliably contribute disproportionately to transmission. The identity of superspreaders was unstable: the Spearman correlation between a host’s number of secondary cases in two independent outbreaks on the same network, among hosts infected in both, was 0.41 on heterogeneous networks and 0.11 on Poisson networks, against 0.53 and 0.15 without competition (Supplementary Fig. S9c). Immunizing the 10% of hosts who transmitted most in a previous outbreak reduced the attack rate in a new outbreak on heterogeneous networks from 29% to 10%, better than immunizing at random (22%), whereas selecting an equal number from the previously infected population by their number of contacts reduced it to 6%, as low as immunizing the 10% with most contacts in the whole population (6%; Supplementary Fig. S9a). Relative to no immunization, immunizing past top transmitters reduced the attack rate by 66% on heterogeneous networks, against 24% for random and 80% for contact-based immunization; on Poisson networks it was little better than random immunization (33% versus 28%, against 43%; Fig. 6d,e). Holding the basic reproduction number fixed, the number of contacts per person made little difference to the resulting overdispersion (Supplementary Fig. S10).

## Discussion

Whenever infectious people share contacts, the number of people each infects depends on how many neighbours remain susceptible and which infectious person reaches them first. In our simulations this mechanism generated overdispersion even among identical hosts. Across the empirical series, which included outbreaks of SARS-CoV-1 and SARS-CoV-2, cumulative *k* declined as successive generations were added. Those observations alone cannot separate competition from changes in ascertainment or mean transmission. A related depletion of available contacts occurs in respondent-driven sampling, where participants recruit others along the same social network ^40^.

Huang, Almquist and Butts recently showed that competition among infectious people lowers realized reproduction below the reproduction number expected from susceptible contacts, by an average of 39% in a calibrated network model of early COVID-19 in King County, Washington ^12^. Our results extend this from the mean of the offspring distribution to its dispersion, the quantity used to infer heterogeneity between hosts and to design targeted control.

These findings matter for inference and control. Estimates of *k* from contact tracing summarize realized transmission, which combines host traits, contact structure, epidemic phase and competition; they should not be equated with the dispersion of infectiousness, and they propagate into forecasts of outbreak size ^18^.

In practice, the generation at which observation of an outbreak begins, the contact network and the susceptibility of contacts are rarely known. Comparing *k* between pathogens, settings or phases of an outbreak therefore requires accounting for generation and for the susceptibility of contacts, and the most informative contact-tracing studies would record the contacts that were not infected and their immune status, not only the infections that occurred, and would account for infections that go unobserved ^15;17^. Repeated carriage sampling and serotyping helped infer pneumococcal transmission across age groups and settings ^41^. In our simulations, immunizing people by their number of contacts prevented more infections than immunizing those who had transmitted most in a previous outbreak, although past transmitters remained a better guide than chance. We did not evaluate interventions directed at settings; our results are consistent with, but do not test, the value of setting-based control of superspreading events ^3^ and of policies that reshape contact across spatial scales ^42;43^.

Some published outbreaks had lower *k* than any of the identical-host scenarios we examined. Competition in those scenarios accounts for only part of the observed range. Differences in pathogen load, behaviour and exposure are plausible additional sources of variation ^44–47^. Observed variation in transmission combines intrinsic and endogenous components. In our simulations this endogenous component grew as outbreaks progressed, even with complete observation of infections. Separating the two requires information on susceptible contacts as well as on the infections that occurred. Recognizing that competition for susceptibles generates heterogeneity is a prerequisite for measuring how much heterogeneity hosts themselves contribute.

## Methods

### Transmission trees

We screened the 382 trees in OutbreakTrees ^13^, historical contact-tracing series ^1;7;23;25;48–56^, additional published reconstructions, mainland China transmission pairs ^26^, and a school pertussis network from Busan ^57^. Trees from one source and setting were pooled. We checked duplicate records and compared offspring in each generation with the number of cases in the next. Supplementary Methods document the source corrections, an overlap between the Shenzhen and mainland China records, six series with incomplete links or inconsistent counts, and sensitivity analyses. A root is a case in the earliest reported generation, which we indexed as zero. Several roots can start a series. The first detected patient (the index case) may belong to a later generation. We retained cases through the last reported generation and excluded cases with unknown generation. For Fig. 1 we selected the largest outbreak per pathogen with finite cumulative estimates in at least five generations, then the six largest of these. Selection used outbreak size and the availability of estimates. Supplementary Fig. S1 shows the remaining primary series.

### Estimating dispersion

We estimated negative binomial *k* by maximum likelihood ^58^. For each *k* the fitted mean is the sample mean, giving a one-dimensional profile likelihood and 95% profile intervals. We distinguish fits at the Poisson boundary (*k → ∞*) and unbounded upper limits. For the meta-regression of log *k* on generation, we used cumulative estimates with finite profile intervals and at least two eligible generations per outbreak. We estimated sampling variances from the log interval widths and fitted outbreak-specific random intercepts and slopes with unrestricted covariance ^59^. Confidence intervals and *P* values use outbreak-clustered robust variances because successive cumulative estimates share cases. In analyses excluding early generations we removed the individual cases before refitting every cumulative distribution.

We simulated 500 datasets under each of two comparisons. Both kept the observed number of cases per generation and held offspring dispersion fixed within each outbreak. One used the outbreak-wide mean as the underlying mean for draws in every generation. The other matched each generation’s observed mean. For outbreaks in which all observed roots transmitted, simulated roots were required to transmit. For the other outbreaks, roots could have zero offspring. We applied the same cumulative fits and regression to observed and simulated cases. The within-generation analysis used all individual counts, including all-zero outbreak-generation groups, in a negative binomial mixed model with outbreak and outbreak-by-generation random intercepts on the mean and dispersion estimated for generations 0, 1, 2, 3, 4 and 5 or later ^60^.

### Networks

Regular, Poisson and negative binomial networks were generated as simple undirected graphs. Negative binomial degree sequences were drawn with the target mean and dispersion, conditioned on being graphical, and realized exactly by degree-preserving edge switching; the realized dispersion of each finite degree sequence varies around the target, and we report target values. Clustered networks were Watts–Strogatz small-world networks with rewiring probability 0.01, 0.1 or 1^61^. To vary clustering without changing anyone’s number of contacts, we also raised the clustering of Poisson-degree networks by degree-preserving, triangle-closing edge swaps (Supplementary Fig. S11). People reached through a contact are biased towards well-connected people ^33^, so degree dispersion estimated from the contacts of sampled people differs from that of the network, whereas uniform samples recover it (Supplementary Fig. S12). School networks were built from proximity-sensor records of students and staff in three 2012 deployments ^32^: two people were linked if either sensor received at least five messages from the other with received signal strength of at least 230 during the school day, and stationary sensors were removed. The vertex set came from qualifying sensor pairs. Removing stationary sensors and self-links left some recorded individuals isolated. Individuals absent from every qualifying pair did not enter the network.

### Discrete-generation model

Outbreaks began with one randomly chosen infected host in a fully susceptible population. In each generation every infectious host attempted to infect each susceptible contact; infected hosts became infectious in the next generation and were removed after one generation, so generations did not overlap. When several infectious hosts were in contact with the same susceptible host, infection was attributed either sequentially, by processing infectious hosts in random order, or by an independent race in which each transmission attempt succeeded independently and the infection was attributed to one successful source chosen at random. We repeated these analyses in partially immune populations, generated by ten preceding epidemics on the same network, each followed by the return of a random 10% of immune hosts to susceptibility (Supplementary Figs S13–S15).

### Continuous-time model

In the continuous-time model each infectious host transmitted to each susceptible contact at rate *β* (multiplied by its relative infectiousness when intrinsic variation was included), latent and infectious periods were gamma distributed with means 2 and 5 days (shape 2), and generations overlapped. The per-contact probability of transmission over an infectious period of a pair without competition, the transmission probability (the secondary attack rate of household studies), is 1 *−* (1 + *βµ_I_/s*)*^−s^* for an infectious period with mean *µ_I_* and shape *s*; *β* was set to give transmission probabilities of 25% or 30%. The network basic reproduction number is *R*_0_ = *T* E[*D*(*D −* 1)]*/*E[*D*] for transmissibility *T* and degree *D* ^29^. Transmission was evaluated in steps of 0.05 days using the exact probability of transmission over the time each infector was infectious within the step; a susceptible person reached by several infectors in the same step was attributed to one of them at random. Dynamic networks used neighbour exchange ^37^: ties were rewired by degree-preserving double-edge swaps at a nominal per-tie rate *ρ* per day. Rejected swaps slightly reduce the realized rate. Each infection’s generation was its infector’s generation plus one.

### Analytical expectation

For an index case, offspring follow the degree distribution thinned by transmissibility *T*; for a case infected through a contact early in an outbreak, offspring follow the excess-degree distribution (the size-biased degree minus one) thinned by *T* ^29^. For negative binomial degree with mean *m* and dispersion *k_d_*, the excess degree is negative binomial with dispersion *k_d_* + 1 and mean *m*(*k_d_* + 1)*/k_d_*; binomial thinning preserves *k*. Poisson degree gives Poisson offspring, and degree *d* on a regular network gives exactly *d −* 1 contacts that a case infected through a contact can infect. These expectations hold for the discrete-generation model, in which transmission along each edge is independent with probability *T*; in the continuous-time model a variable infectious period makes transmissions from the same case dependent, which adds overdispersion even without competition (see Intrinsic heterogeneity and controls).

### Intrinsic heterogeneity and controls

Relative infectiousness *ν* was drawn from a gamma distribution with mean one and shape *k*_int_, multiplying each case’s per-contact transmission rate. As comparators we simulated branching processes with Poisson offspring with mean *Rν*, whose offspring dispersion equals *k*_int_ ^7^, with *R* either fixed or matched to the network’s mean offspring in generations 0–2. Because these comparators place intrinsic variation on the reproduction number rather than on the per-contact rate, we also simulated an exact no-competition counterpart of the network model: each case had Poisson-distributed contacts with the network’s mean degree (for later cases, the excess degree of a Poisson network), drew its own infectious period and *ν*, and infected each contact independently with probability 1 *−* exp(*−βνL*) for infectious period *L*, with every contact a fresh susceptible. Differences between the network and this control isolate depletion and competition from variation in contacts, infectious periods and infectiousness. To separate the effect of variable infectious periods we repeated the network and control simulations with a fixed infectious period of the same mean. Offspring distributions were compared in full (mean, variance, proportion without offspring and tail), not only by *k*.

### Susceptible contacts, secondary cases and targeting

For each case we recorded its number of susceptible contacts when it became infectious and its number of attributed secondary cases. In the discrete model, with per-contact transmission probability one, the susceptible neighbours present at that time are the people that case could infect before any competing case reaches them, so susceptible contacts not infected by the case were infected by competing cases; in the continuous model and on dynamic networks it is a snapshot rather than an expected count. To test targeting, we simulated a previous outbreak on a network (redrawn until it infected at least 5% of hosts), immunized 10% of hosts and introduced infection at a randomly chosen host. Hosts were immunized at random; in order of degree, using the whole network or the degrees of a random 50% or 20% of hosts; or, among hosts infected in the previous outbreak, in order of their number of secondary cases, number of susceptible contacts, degree, or the number of secondary cases they would have had without competition (a draw from the same contacts and infectious period with every contact susceptible). Previous outbreaks were required to infect at least 5%, 20% or 50% of hosts, and infection in the previous outbreak was not carried over: each evaluation outbreak began in a fully susceptible population apart from the immunized hosts, so the experiment tests the information in past transmission, not acquired immunity. Attack rates were compared with no immunization using the same introductions, with 95% intervals from bootstrapping networks. The full comparison used networks of 10,000 hosts (100 networks, 20 introductions each; Supplementary Fig. S9a,b); the percentage reductions in Fig. 6d,e were from a repeat on networks of 5,000 hosts with the same design. Stability of superspreading was measured by the Spearman correlation of each host’s number of secondary cases in two independent outbreaks on the same network, among hosts infected in both and among all hosts, and by the same correlations for the no-competition counterfactual.

### Software

Analyses used R ^62^ with igraph ^63^, metafor ^59^ and glmmTMB ^60^. Simulation settings and replicate numbers are listed in Supplementary Table S5.

## Data availability

The public analysis repository contains outbreak offspring counts by generation, a catalogue of outbreak sources and the aggregate school and simulation results used in the figures and tables (https://github.com/althouse/susceptible_competition). The original outbreak reports are cited in the Supplementary Information. The OutbreakTrees data are available from Dryad ^13^ (https://doi.org/10.5061/dryad.nk98sf7w7). Repeating the school simulations requires access to the individual-level school contact networks described in the original study ^32^. For the school networks, the repository provides aggregate results and the three network illustrations.

## Code availability

The R code, analysis inputs and instructions for refitting the outbreak models, running the simulations and reproducing the figures and tables are available at https://github.com/althouse/susceptible_competition.

## Ethics

The original school proximity-sensor study received approval from the University of Pittsburgh Institutional Review Board (REN15020012 / PRO11120186) under an authorization agreement with the US Centers for Disease Control and Prevention. The Johns Hopkins Bloomberg School of Public Health and University of Liverpool institutional review boards also approved the protocol. Parents could opt their children out, and students could decline to participate ^32^. No separate institutional review board determination was issued for the present secondary analysis of the school contact data.

## Funding and acknowledgements

This work was supported by the US National Institute of General Medical Sciences (NIGMS) through its Models of Infectious Disease Agent Study (MIDAS) grant 1U54GM088491. N.G.R. received support for his work in the MIDAS Network through NIGMS grant R35GM119582. B.M.A. acknowledges Bill and Melinda Gates for their support of the Global Good Fund. B.M.A. received additional funding from an NSF Graduate Research Fellowship (grant no. DGE-0707427), the Santa Fe Institute, and the Omidyar Group. D.A.T.C. holds a Career Award at the Scientific Interface from the Burroughs Wellcome Fund. None of the funders had a role in study design, data collection and analysis, the decision to publish, or preparation of the manuscript.

## Author contributions

B.M.A., J.L. and D.A.T.C. conceived the study. B.M.A. performed the simulations and analyses. N.G.R. contributed statistical methods. All authors interpreted the results and wrote and approved the manuscript.

## Use of generative AI

We used Claude (Anthropic) to review the analysis code and Codex (OpenAI) to revise the code, check reported values against analysis outputs, and format the manuscript. All authors take full responsibility for the content of the manuscript.

## Correspondence

Please address requests for materials to B.M.A.

