## Supplementary Information for "Competition for susceptible contacts generates superspreading among identical hosts"

#### Contents



| | | |
|---|---|---|
| **1** | **Outbreak data** | **2** |
| 1.1 | Sources and selection | 2 |
| 1.2 | Change in dispersion across generations | 3 |
| 1.3 | Estimators that ignore cases without onward transmission | 4 |
| **2** | **Simulation methods** | **5** |
| 2.1 | Networks | 5 |
| 2.2 | Transmission models | 5 |
| 2.3 | Analytical expectation | 6 |
| 2.4 | Basic reproduction numbers of the synthetic networks | 6 |
| 2.5 | Settings and replication | 7 |
| **3** | **Supplementary figures** | **7** |
| **4** | **Outbreaks analysed** | **25** |
| **5** | **Offspring distributions in the network and control simulations** | **28** |
| | **Supplementary references** | **29** |

### 1 Outbreak data

#### 1.1 Sources and selection

We checked all 382 directed transmission trees in OutbreakTrees[1] for connectivity, acyclicity, a single root, at most one infector per case and agreement with the reported size and depth. We pooled trees from the same source and setting. We also used published contact-tracing series, the author-released mainland China transmission pairs[2] and a transcription of the Busan pertussis network[3]. An independent comparison against the published Busan figure confirmed 44 directed links and components of 32, 13 and two cases. One additional case had no known link or generation and was excluded. The 47 linked cases give mean offspring 0.94 and $k = 0.23$.

The primary analysis comprises 120 outbreak series, 5,995 cases and 19 pathogens (Table S6). Generation zero is the first reported generation. For each series we compared the number of offspring in one generation with the number of cases in the next. In Jezek et al.[4], Table 1 gives frequencies of index-case profiles. Expanding the frequencies gives 147 index cases, 114 with no offspring, followed by 47, 11, three and one case. In Wells et al.[5], two possible infectors are shown for the same final case. Crediting that case once gives a generation-specific offspring distribution that is identical for either choice of parent. For five children who could have acquired infection from either of the first two cases, we retained the earlier transcription's allocation of three and two. The source does not distinguish the possible root allocations. Six other series failed the count check. We retained Henderson (Dahomey), Shooter (West Midlands and Salford), Varia (Toronto), Shen (China, 2020) and Amemiya (Japan, 2025) for sensitivity analyses. The last two include cases with a reported generation and an unresolved infector. The other four have unresolved differences in their historical counts.

Table S1 records seven duplicate series and one partial overlap. A Shenzhen tree includes links from case 20 to cases 68 and 69 that also occur in the mainland China data. We kept the pooled dataset and omitted the four-case Shenzhen tree in the primary analysis. Possible overlap with 20 other Chinese OutbreakTrees series from 2020 could not be resolved from the published identifiers. A sensitivity analysis removes the pooled dataset and reinstates Shenzhen. For the six main figure panels we required finite cumulative estimates in at least five generations, selected the largest eligible outbreak per pathogen and then took the six largest. Supplementary Fig. S1 shows all other primary series.

**Table S1 Duplicate or overlapping outbreak records.** For the seven duplicate series we kept the explicitly linked tree. For the partial Shenzhen overlap we kept the larger mainland China dataset.

| Omitted record | Retained record | Cases[a] | Last gen.[a] |
| --- | --- | ---: | ---: |
| SARS, Singapore (CDC 2003, LS) | SARS, Singapore (CDC 2003, OT) | 174 / 172 | 6 / 6 |
| SARS, Beijing (Shen 2004, LS) | SARS, Beijing (Shen 2004, OT) | 73 / 70 | 3 / 3 |
| Smallpox, Kuwait (Arita 1970, LS) | Smallpox, Kuwait (Arita 1970, OT) | 5 / 33 | 3 / 4 |
| Nipah, Faridpur (Gurley 2007, LS) | Nipah, Faridpur (Gurley 2007, OT) | 34 / 34 | 4 / 4 |
| Ebola, Gulu (Francesconi 2003, LS) | Ebola, Gulu (Francesconi 2003, OT) | 27 / 27 | 3 / 3 |
| COVID-19, Bavaria (Böhmer 2020, CT) | COVID-19, Bavaria (Böhmer 2020, OT) | 17 / 17 | 4 / 4 |
| Influenza, Beijing (Liu 2010, LS) | Influenza, Beijing (Zhang 2016, OT) | 28 / 40 | 3 / 5 |
| COVID-19, Shenzhen (Media 2020, OT) (partial overlap) | COVID-19, China (pooled) (Xu 2020, CT) | 4 / 2050 | 1 / 5 |

[a] Omitted / retained record.

#### 1.2 Change in dispersion across generations

We repeated the cumulative analysis after removing all cases in the first generation or first two generations of each outbreak. This changes both the numbers of cases and the generations with estimable dispersion. Table S2 also reports results after restoring the six partially linked or nonconserving case series, changing the treatment of the mainland China overlap, restricting to early generations and removing terminal generations. After root cases were removed, replacing the pooled mainland China dataset with the Shenzhen tree gave a ratio of 0.92 (95% CI 0.86–0.99), compared with 0.95 (0.89–1.02) in the primary analysis.

**Table S2 Change in cumulative offspring dispersion per generation.** Random-effects meta-regression of $\log k$ on generation with outbreak-specific intercepts and slopes and outbreak-clustered robust inference. Early or terminal cases were removed before refitting the cumulative distributions.

| Analysis | Outbreaks | Ratio per generation (95% CI) | $P$ |
|---|---:|---:|---|
| All generations | 46 | 0.85 (0.79–0.91) | $< 0.001$ |
| Generations 0–5 | 45 | 0.81 (0.77–0.84) | $< 0.001$ |
| Excluding pooled China clusters (Xu 2020) | 45 | 0.85 (0.78–0.92) | $< 0.001$ |
| Root cases excluded | 35 | 0.95 (0.89–1.02) | 0.126 |
| Cases in generations 0 and 1 excluded | 19 | 1.03 (0.96–1.11) | 0.342 |
| *Adding six partially linked or nonconserving series* | | | |
| All generations | 48 | 0.85 (0.79–0.91) | $< 0.001$ |
| Root cases excluded | 37 | 0.95 (0.89–1.01) | 0.110 |
| Cases in generations 0 and 1 excluded | 21 | 1.00 (0.93–1.08) | 0.932 |
| *Excluding Xu and restoring Shenzhen* | | | |
| All generations | 45 | 0.85 (0.78–0.92) | $< 0.001$ |
| Root cases excluded | 34 | 0.92 (0.86–0.99) | 0.034 |
| Cases in generations 0 and 1 excluded | 19 | 1.03 (0.96–1.11) | 0.342 |
| *Excluding observed terminal generations* | | | |
| All generations | 31 | 0.82 (0.72–0.92) | 0.001 |
| Root cases excluded | 27 | 0.96 (0.88–1.05) | 0.381 |
| Cases in generations 0 and 1 excluded | 10 | 1.11 (0.97–1.27) | 0.108 |

The within-generation mixed model includes all-zero outbreak-generation groups (717 cases in 120 groups). All 717 terminal cases had zero recorded offspring in the primary data, which require closed generation counts. An observed end to a chain can reflect either the end of transmission or the end of follow-up. Within-generation $k$ was 5.4 (95% CI 4.3–6.9) among roots and 0.21–0.32 in generations one to four. The generation-five-and-later estimate was 4.8 (95% CI 1.6–13.9) across 494 cases. Omitting the Pennsylvania influenza outbreak left 225 late-generation cases and gave 1.32 (95% CI 0.50–3.48).

Both simulated comparisons fitted one dispersion per outbreak using non-root cases. For the stationary comparison, we fitted dispersion around the mean among non-root cases, then simulated counts using the mean among all cases in that outbreak. Where every observed root transmitted, we conditioned the simulated root counts on being positive. The matched comparison used generation-specific means for fitting and simulation and applied the same root selection. For a selected root group with observed mean one, all simulated roots had one offspring. Jezek included non-transmitting roots, so both comparisons allowed its roots to have zero offspring. In each comparison 53 outbreaks had insufficient information to fit a dispersion. They received the median finite fitted value (0.245 for the stationary comparison and 0.378 for the matched comparison). We simulated counts with the observed number of cases in each generation and refitted the same regression. These count simulations need not form a connected transmission tree.

#### 1.3 Estimators that ignore cases without onward transmission

To examine the effect of observing only cases that transmitted, we compared conventional and zero-truncated negative binomial fits in a separate validation grid of 500 hosts and 20 outbreaks per setting. We compared 16 negative binomial network settings at three generation cutoffs (48 comparisons). One truncated fit did not converge. Among the remaining 47, the two estimates deviated in the same direction from the realized degree dispersion in 36 comparisons (Table S3). On denser networks, truncated estimates often approached the lower fitting bound after several generations were included.

**Table S3 Standard and zero-truncated estimates of offspring dispersion.** Legacy validation run on 500-host negative binomial networks. Offspring counts accumulate through the stated generation.

| Mean degree | Degree $k$ | Through gen. | Offspring $k$ | Zero-truncated $k$ | Same direction |
|---:|---:|---:|---:|---:|---:|
| 1.5 | 0.11 | 1 | 0.40 | 3.49 | yes |
| 1.5 | 0.11 | 3 | 0.32 | 0.16 | yes |
| 1.5 | 0.11 | 5 | 0.24 | 0.08 | no |
| 3.0 | 0.12 | 1 | 0.33 | 0.18 | yes |
| 3.0 | 0.12 | 3 | 0.20 | $\to 0$ | no |
| 3.0 | 0.12 | 5 | 0.16 | $\to 0$ | no |
| 6.0 | 0.12 | 1 | 0.35 | 0.25 | yes |
| 6.0 | 0.12 | 3 | 0.13 | – | – |
| 6.0 | 0.12 | 5 | 0.12 | $\to 0$ | no |
| 12.0 | 0.12 | 1 | 0.23 | $\to 0$ | no |
| 12.0 | 0.12 | 3 | 0.11 | $\to 0$ | yes |
| 12.0 | 0.12 | 5 | 0.10 | $\to 0$ | yes |
| 1.5 | 0.53 | 1 | 0.57 | 1.17 | yes |
| 1.5 | 0.53 | 3 | 1.29 | 1.40 | yes |
| 1.5 | 0.53 | 5 | 0.71 | 0.51 | no |
| 3.0 | 0.53 | 1 | 1.07 | 1.34 | yes |
| 3.0 | 0.53 | 3 | 0.54 | 0.12 | no |
| 3.0 | 0.53 | 5 | 0.35 | $\to 0$ | yes |
| 6.0 | 0.52 | 1 | 1.22 | 1.48 | yes |
| 6.0 | 0.52 | 3 | 0.26 | $\to 0$ | yes |
| 6.0 | 0.52 | 5 | 0.21 | $\to 0$ | yes |
| 12.0 | 0.54 | 1 | 1.05 | 1.00 | yes |
| 12.0 | 0.54 | 3 | 0.18 | $\to 0$ | yes |
| 12.0 | 0.54 | 5 | 0.15 | $\to 0$ | yes |
| 1.5 | 1.04 | 1 | 1.03 | 1.09 | no |
| 1.5 | 1.04 | 3 | 1.78 | 2.27 | yes |
| 1.5 | 1.04 | 5 | 1.45 | 1.17 | yes |
| 3.0 | 1.01 | 1 | 1.49 | 1.40 | yes |
| 3.0 | 1.01 | 3 | 0.83 | 0.52 | yes |
| 3.0 | 1.01 | 5 | 0.52 | 0.09 | yes |
| 6.0 | 1.04 | 1 | 1.96 | 1.92 | yes |
| 6.0 | 1.04 | 3 | 0.39 | $\to 0$ | yes |
| 6.0 | 1.04 | 5 | 0.25 | $\to 0$ | yes |
| 12.0 | 1.08 | 1 | 1.30 | 1.30 | yes |
| 12.0 | 1.08 | 3 | 0.17 | $\to 0$ | yes |
| 12.0 | 1.08 | 5 | 0.15 | $\to 0$ | yes |

**Table S3** Standard and zero-truncated estimates of offspring dispersion (continued).

| Mean degree | Degree $k$ | Through gen. | Offspring $k$ | Zero-truncated $k$ | Same direction |
|---:|---:|---:|---:|---:|---:|
| 1.5 | 2.43 | 1 | 2.48 | 1.19 | no |
| 1.5 | 2.43 | 3 | 2.53 | 1.92 | no |
| 1.5 | 2.43 | 5 | 2.60 | 1.53 | no |
| 3.0 | 2.68 | 1 | 3.59 | 4.05 | yes |
| 3.0 | 2.68 | 3 | 2.56 | 2.66 | yes |
| 3.0 | 2.68 | 5 | 1.19 | 0.76 | yes |
| 6.0 | 2.59 | 1 | 3.05 | 2.97 | yes |
| 6.0 | 2.59 | 3 | 0.61 | 0.32 | yes |
| 6.0 | 2.59 | 5 | 0.32 | 0.01 | yes |
| 12.0 | 2.62 | 1 | 2.67 | 2.63 | yes |
| 12.0 | 2.62 | 3 | 0.16 | $\rightarrow 0$ | yes |
| 12.0 | 2.62 | 5 | 0.15 | $\rightarrow 0$ | yes |

### 2 Simulation methods

#### 2.1 Networks

Regular networks were random $d$-regular graphs. Poisson networks were Erdős–Rényi graphs with edge probability $m/(n-1)$ for mean degree $m$. For negative binomial networks we drew degree sequences with the target mean and dispersion, rejected sequences that were not graphical (recording the rejections) and realized each accepted sequence exactly as a simple graph by degree-preserving edge switching, so the final graph preserves the sampled degrees. The dispersion of the sampled sequence varies around the target. Small-world networks were generated with the Watts–Strogatz model[6]. School networks were constructed from one-day proximity-sensor deployments in 2012 in an elementary (BHE), a middle (CMS) and a high (BHHS) school[7]. Following the original study protocol, we used messages from the core school day (sensor integer sequence numbers 301–399) with received signal strength of at least 230, linked two people if either sensor received at least five such messages from the other, and removed stationary sensors and sensors that logged invalid identifiers. Only devices appearing in qualifying pairs entered the initial graph. After removing stationary devices and self-links, the retained school networks contained 231, 252, 195 people (16, 5, 1 with degree zero) with mean degree 6.7–7.1 and clustering coefficients 0.34–0.57.

#### 2.2 Transmission models

*Discrete generations.* Infectious hosts attempt to infect each susceptible contact once and recover after one generation. Infections with several possible infectors are attributed sequentially (infectious hosts processed in random order) or by independent races (each successful attempt is equally likely to be credited). With the same random numbers both rules infect the same hosts and differ only in attribution.

*Continuous time.* Latent and infectious periods are gamma distributed (means 2 and 5 days, shape 2). Each infectious host transmits to each susceptible contact at rate $\beta\nu_i$, where $\nu_i$ is relative infectiousness (one for identical hosts). The probability that one infectious host infects one susceptible contact over its infectious period, with no competition, is the per-contact transmission probability $T = 1-(1+\beta\mu_I/s)^{-s}$, and $\beta$ is chosen to match a target $T$. The network basic reproduction number is $R_0 = T\,\mathrm{E}[D(D-1)]/\mathrm{E}[D]$

with transmissibility $T$ equal to the transmission probability[8]. Time advances in steps of 0.05 days; transmission over each step uses the exact probability for the time each infector was infectious, and a susceptible host reached by several infectors within one step is credited to one at random. Dynamic networks rewire ties by degree-preserving double-edge swaps at the stated nominal per-tie rate, with rejected swaps reducing the realized rate[9].

*Intrinsic heterogeneity.* Relative infectiousness $\nu_i$ is gamma distributed with mean one and shape $k_{\text{int}}$. The comparator branching process has Poisson offspring with mean $R\nu_i$ and offspring dispersion $k_{\text{int}}$.

#### 2.3 Analytical expectation

For an index case chosen uniformly at random, the number of contacts it can infect follows the degree distribution $p_d$; for a case infected through a contact in the tree-like early phase, they follow the excess-degree distribution $q_d = (d+1)p_{d+1}/\mathrm{E}[D]$[8]. Independent transmission with probability $T$ thins both binomially. If $D$ is negative binomial with mean $m$ and dispersion $k_d$, the excess degree is negative binomial with dispersion $k_d + 1$ and mean $m(k_d + 1)/k_d$, and binomial thinning leaves the dispersion unchanged. Thus, before susceptible contacts are depleted, offspring of cases after the index case are less overdispersed than contacts; the subsequent fall below $k_d$ is produced by depletion and competition.

#### 2.4 Basic reproduction numbers of the synthetic networks

In the discrete-generation model of main-text Figs. 2, 4 and 5, the per-contact transmission probability is one, so the basic reproduction number equals the mean excess degree: the mean degree $m$ on Poisson networks, $m - 1$ on regular networks and $m(1 + 1/k_d)$ on negative binomial networks with degree dispersion $k_d$ (Supplementary Table S4). Networks with the same mean degree therefore differ in $R_0$, and we compare them by mean degree because competition depends on the number of contacts and on the per-contact transmission probability separately, not only on their product. Supplementary Fig. S10 holds $R_0$ fixed while varying the number of contacts.

**Table S4 Basic reproduction number implied by each synthetic network** (discrete-generation model with per-contact transmission probability one).

| Network | Mean degree | | | |
| --- | --- | --- | --- | --- |
| | 1.5 | 3 | 6 | 12 |
| Regular | – | 2 | 5 | 11 |
| Poisson | 1.5 | 3 | 6 | 12 |
| Negative binomial, $k_d = 0.1$ | 16.5 | 33 | 66 | 132 |
| Negative binomial, $k_d = 0.5$ | 4.5 | 9 | 18 | 36 |
| Negative binomial, $k_d = 1$ | 3 | 6 | 12 | 24 |
| Negative binomial, $k_d = 2.5$ | 2.1 | 4.2 | 8.4 | 16.8 |

#### 2.5 Settings and replication

Supplementary Table S5 gives the size of every simulation. Offspring were pooled across outbreaks within a condition, and $k$ was estimated with 95% profile-likelihood intervals, which treat pooled cases as independent and therefore understate uncertainty when outbreaks share a graph.

**Table S5 Simulation settings.** School and clustering outbreaks start at a randomly chosen host with at least one contact. The analytical pilot records offspring through generation two. The branching and fresh-contact controls track offspring through generation eight. Other network outbreaks in these comparisons run to extinction.

| Analysis (figures) | Model | Hosts | Replication |
| --- | --- | ---: | --- |
| Synthetic grid (Figs 2, 4, 5) | Discrete, $T = 1$ | 10,000 | 1,000 outbreaks (main conditions), 200 (other grid points); new graph per outbreak |
| Schools (Fig. 3, Supp. Fig. S5) | Continuous | 195–252 | 500 outbreaks per school and $R_0$ |
| Realistic transmission (Fig. 6, Supp. Fig. S7) | Continuous | 10,000 | 20 graphs $\times$ 10 outbreaks |
| Controls and non-identifiability (Fig. 6, Supp. Fig. S6) | Continuous; branching | 10,000 | 200 outbreaks or trees |
| Targeting (Supp. Fig. S9) | Continuous; discrete | 10,000 | 100 graphs $\times$ 20 introductions per strategy |
| Targeting, repeat (Fig. 6d,e) | Continuous | 5,000 | 100 graphs $\times$ 20 introductions per strategy |
| Attribution pilot (Supp. Fig. S4) | Discrete | 5,000 | 40 paired outbreaks per setting |
| Analytical pilot (Supp. Fig. S3) | Discrete | 5,000 | 10 graphs $\times$ 50 index cases |
| Zero-truncated validation (Table S3) | Discrete | 500 | 20 outbreaks per setting |
| Small-world clustering (Supp. Fig. S8) | Continuous | 10,000 | 20 graphs $\times$ 10 outbreaks |
| Fixed $R_0$ (Supp. Fig. S10) | Discrete | 10,000 | 20 graphs $\times$ 10 outbreaks |
| Prior immunity (Supp. Figs S13–S15) | Discrete, $T = 1$ | 10,000 | 50 immunity landscapes $\times$ 4 outbreaks |
| Clustering control (Supp. Fig. S11) | Continuous | 10,000 | 20 graphs $\times$ 10 outbreaks |
| Network sampling (Supp. Fig. S12) | – | 10,000 | 100 networks, 500 sampled hosts |
| Larger networks (Fig. S16) | Discrete, $T=0.2$ | 20,000 | 20 graphs $\times$ 10 outbreaks |
| Empirical null (Fig. 1, Supp. Fig. S2) | Negative binomial | – | 500 datasets per comparison |

### 3 Supplementary figures

Figures S1 and S2 present the outbreak series and the comparison with fixed-dispersion simulations. Figures S3–S6 cover the early-generation prediction, attribution, school networks and intrinsic heterogeneity. Figures S7–S12 cover realistic transmission, clustering, targeting, fixed $R_0$ and network sampling. Figures S13–S15 cover prior immunity and Fig. S16 shows the 20,000-host simulations. Table S5 gives the simulation settings.

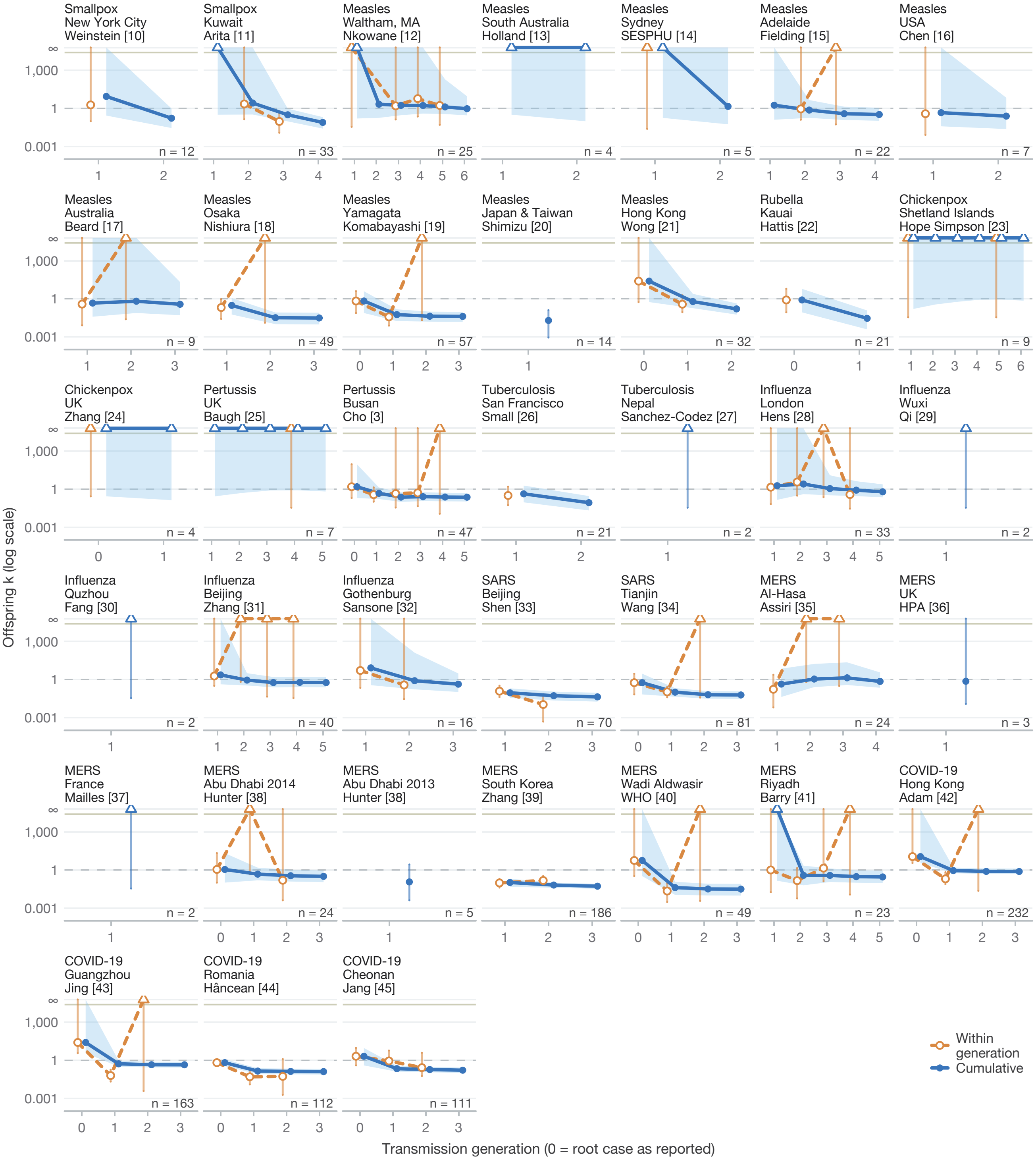


**Figure S1 Offspring dispersion by generation in all other published outbreaks (part 1 of 3).** Within-generation and cumulative estimates for the remaining primary outbreaks, ordered by pathogen and publication year. These panels show all estimable generations, including those beyond generation ten and those with fewer than ten cases. Each panel gives the pathogen, place and source. The bracketed numbers identify the sources in the supplementary references [3;5;10–119].

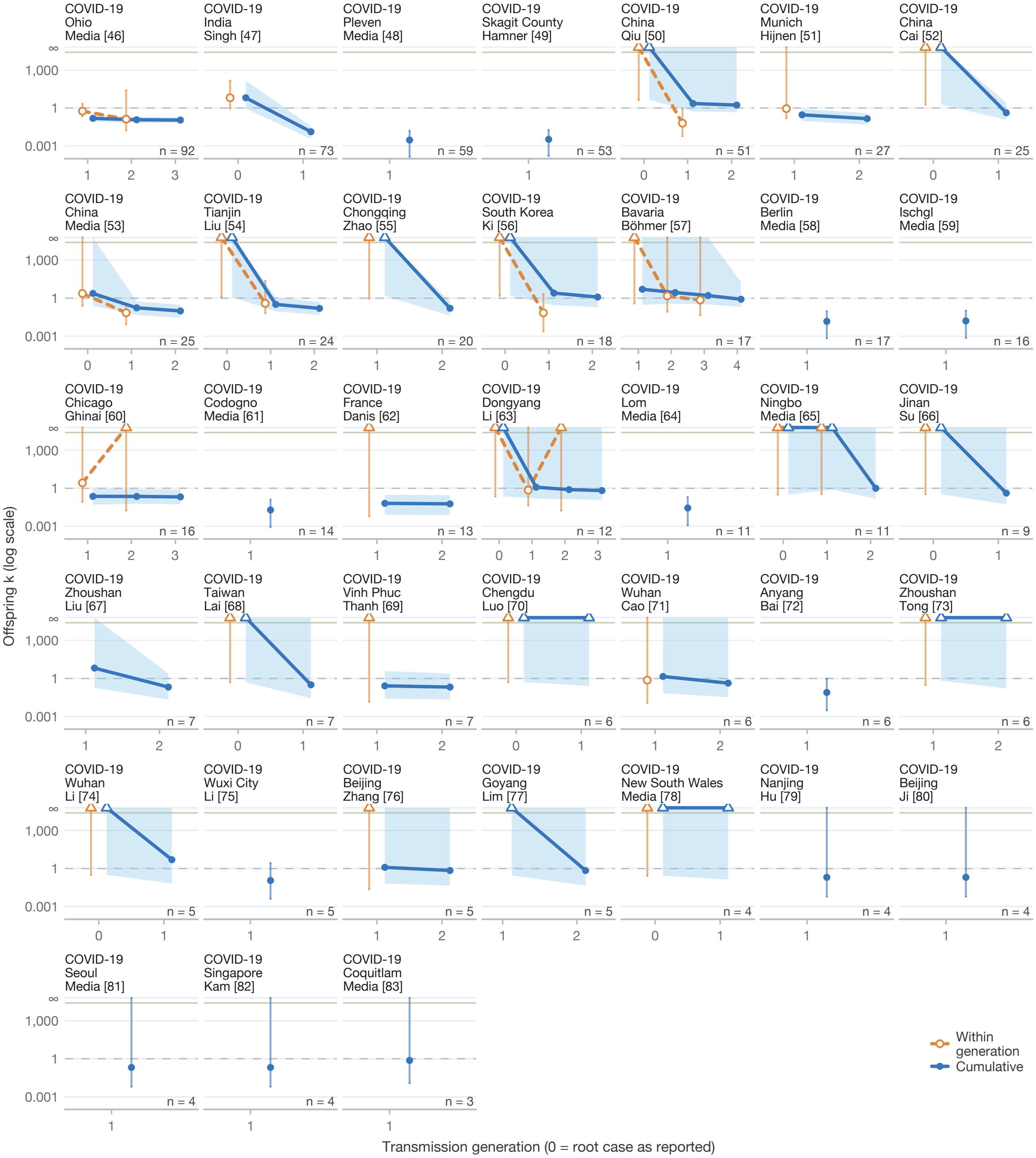


**Supplementary Fig. S1 (continued; part 2 of 3).**

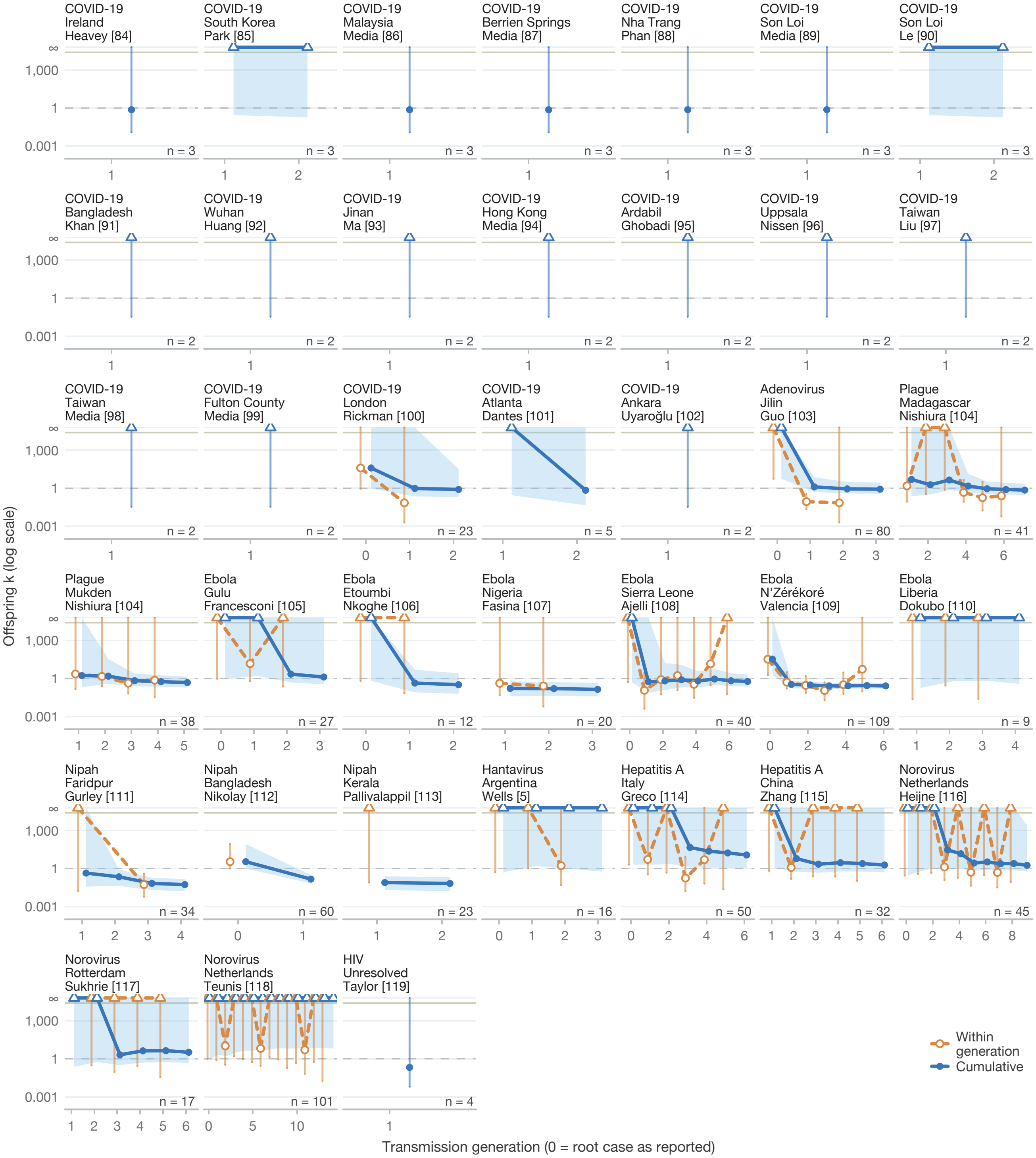


**Supplementary Fig. S1 (continued; part 3 of 3).**

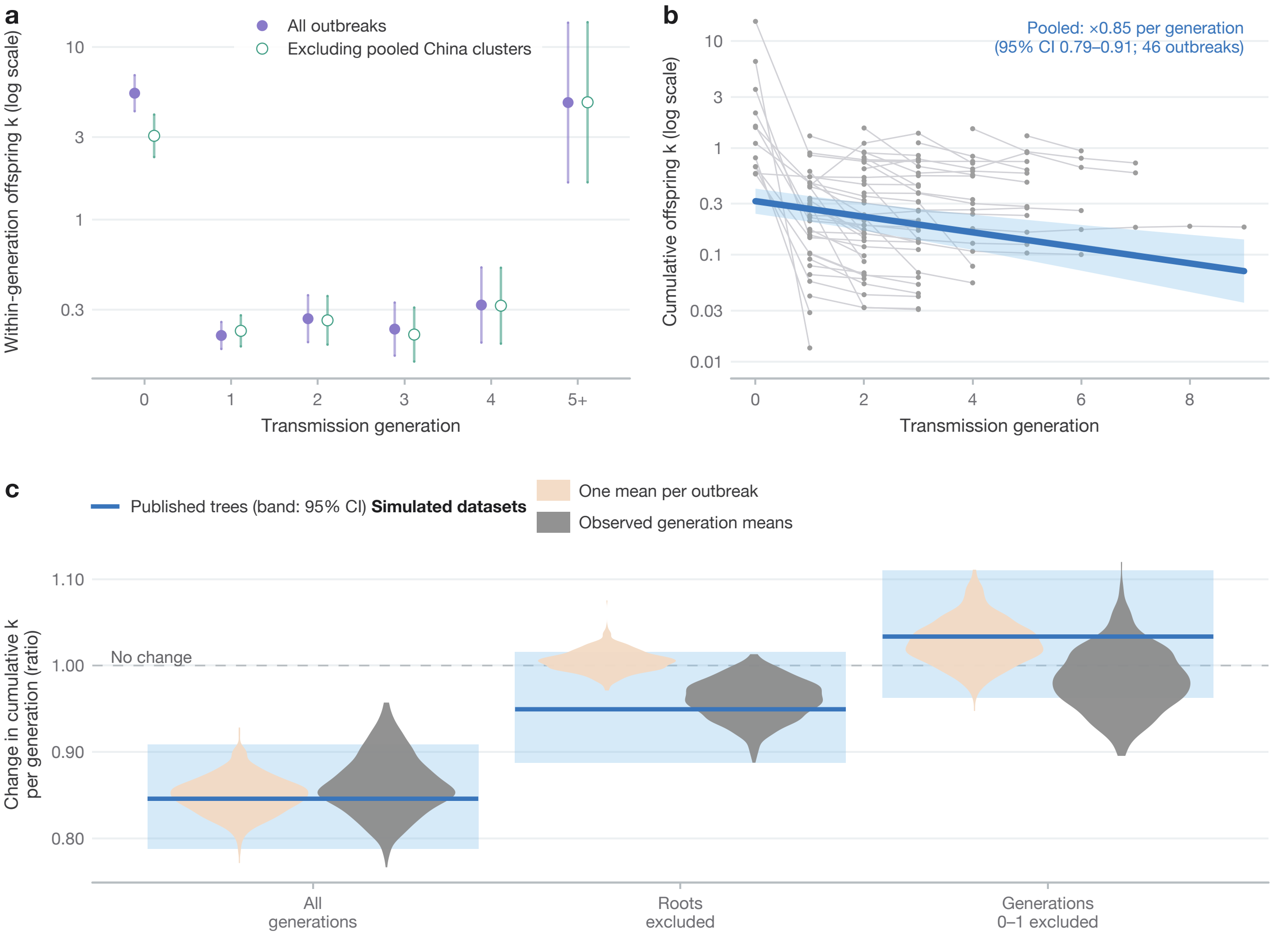


**Figure S2 Change in offspring dispersion across generations.** (a) Within-generation $k$ from the mixed model for all primary outbreaks and after replacing the pooled mainland China series with the Shenzhen tree. (b) Cumulative $k$ for the 46 outbreaks with finite estimates and intervals at two or more generations (grey) and the pooled regression (blue). (c) Observed change per generation for all cases, after removing roots and after removing the first two generations (blue with 95% confidence intervals). Violins show 500 datasets per comparison with fixed dispersion and either constant outbreak means (orange) or generation-specific means (grey). Dashed line, no change.

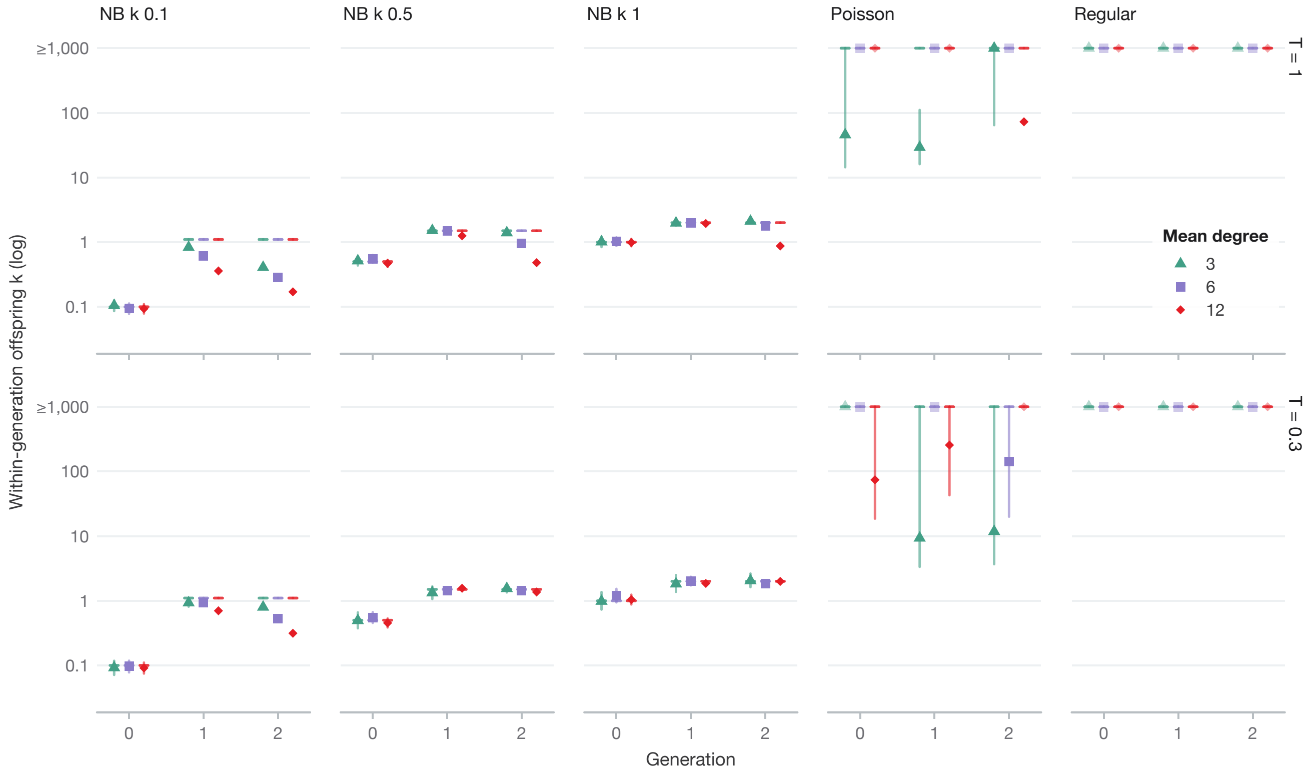


**Figure S3 Early offspring distributions follow the network, and competition then increases dispersion.** Within-generation offspring $k$ for generations 0–2 in the discrete-generation model (separate 5,000-host pilot) (points, 95% profile-likelihood intervals) against the generating-function prediction (horizontal bars) for negative binomial (degree dispersion 0.1, 0.5 and 1), Poisson and regular networks with mean degree 3, 6 and 12 and transmissibility 1 or 0.3. Faded points indicate Poisson-boundary fits; finite estimates and interval limits of 1,000 or more are plotted at the upper tick. The main text reports two corresponding estimates from the 10,000-host production grid. Index cases inherit the degree distribution and cases infected through a contact inherit the excess-degree distribution; departures in later generations reflect depletion of and competition for susceptible contacts.

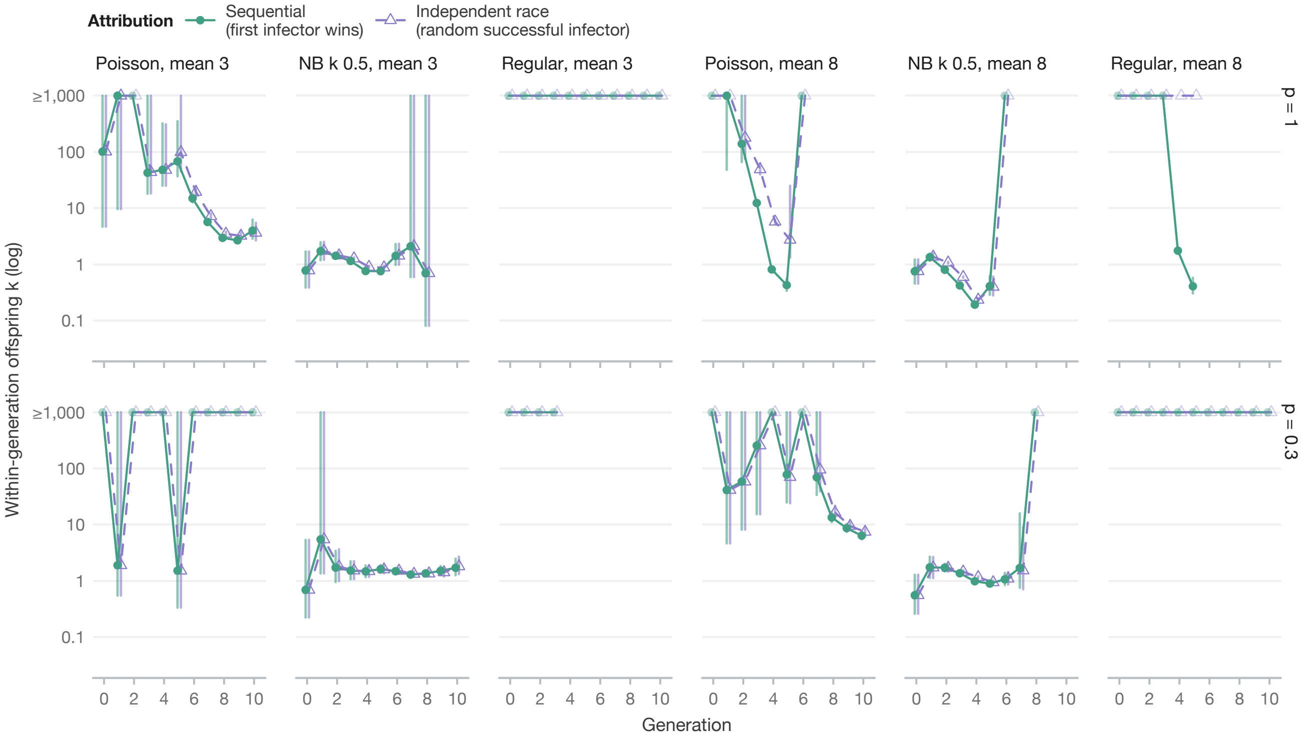


**Figure S4 Attribution of infections with several possible infectors.** Within-generation offspring $k$ by generation under sequential attribution (infectious hosts processed in random order; first infector wins) and independent races (each infection attributed at random among the infectors whose transmission attempts succeeded), in a paired exploratory comparison (identical infection sets), on Poisson, negative binomial (degree dispersion 0.5) and regular networks with mean degree 3 and 8 and per-contact transmission probability 1 (top) or 0.3 (bottom); 5,000 hosts, 40 paired outbreaks per condition. Bars are 95% profile-likelihood intervals. At the upper tick, faded points indicate Poisson-boundary fits and full-colour points are finite estimates of 1,000 or more. Generations in which all cases had zero offspring have no identifiable $k$ and are omitted.

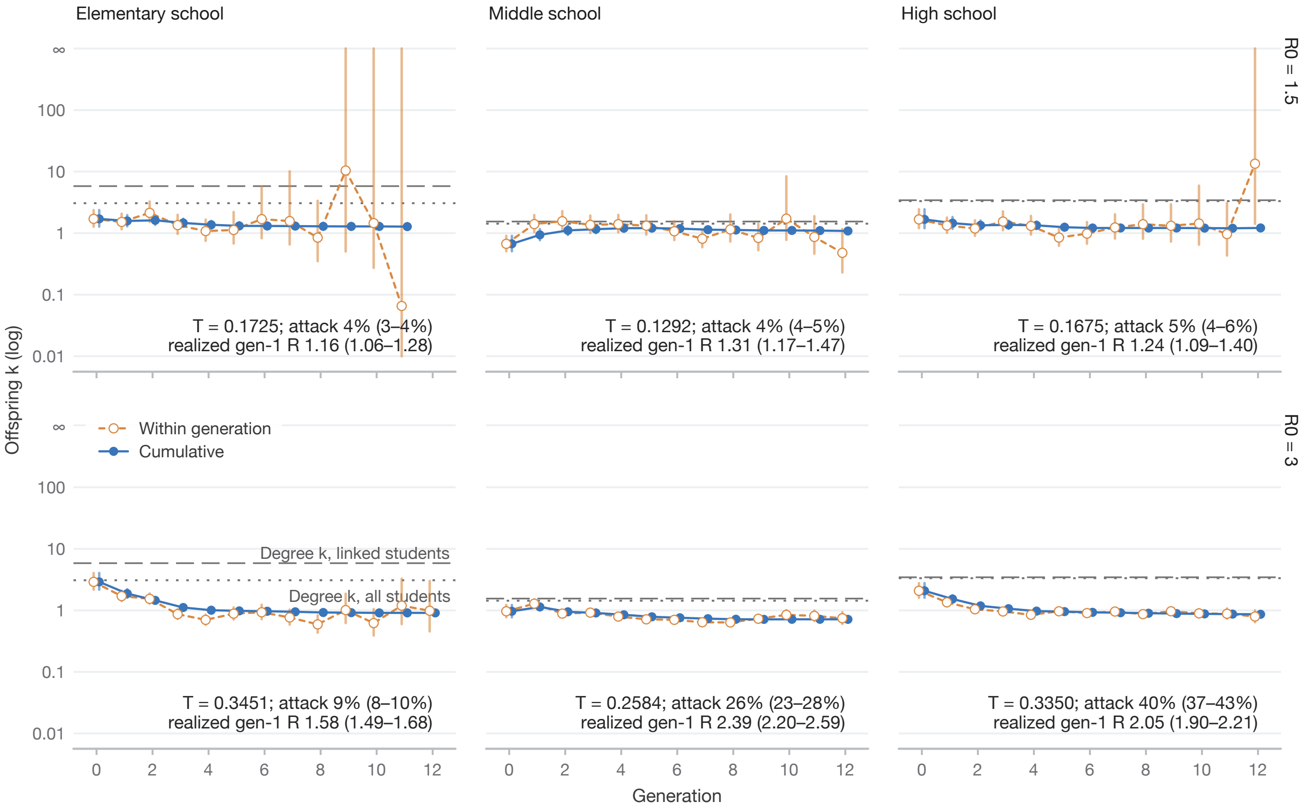


**Figure S5 Outbreaks on empirical school contact networks at realistic transmission.** Within-generation (orange) and cumulative (blue) offspring $k$ by generation in the continuous-time model on the elementary, middle and high school networks, with per-contact transmission $T$ set so that the nominal configuration-model $R_0$ is 1.5 (top) or 3 (bottom); 500 outbreaks per panel, seeded in people with at least one contact. Dotted and dashed lines give the degree dispersion of all people and of people with at least one contact. Text gives the input $T$, together with the attack rate and the mean number infected by generation-1 cases (realized $R$). The latter two estimates have 95% intervals. Bars are 95% profile-likelihood intervals for $k$; the $\infty$ tick denotes an unbounded upper limit.

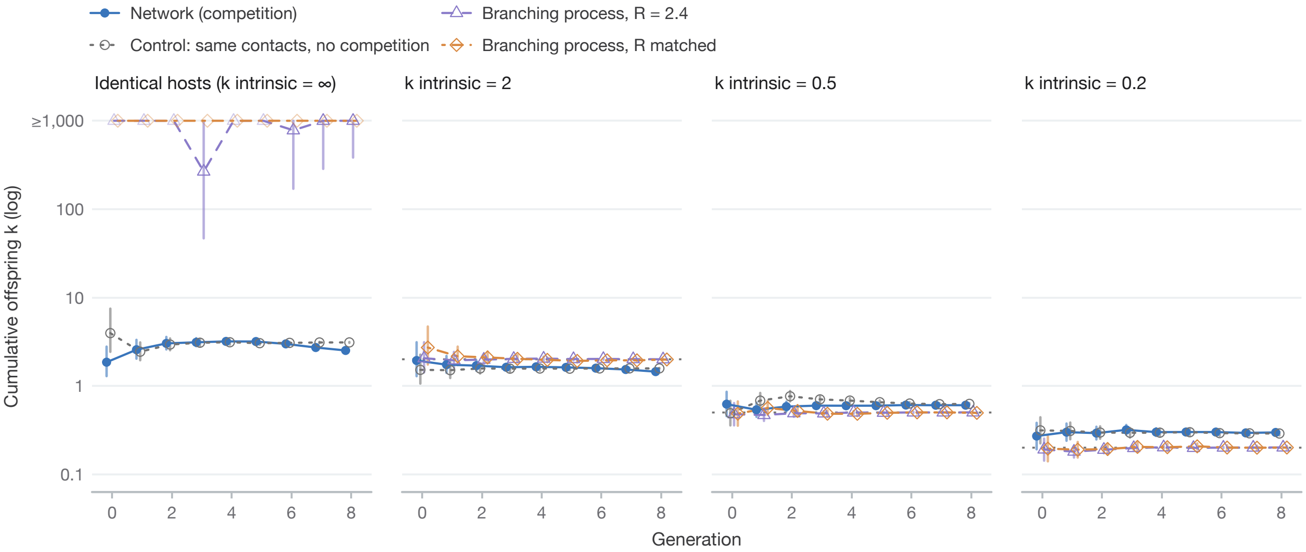


**Figure S6 Offspring $k$ alone does not identify the source of heterogeneity.** Cumulative offspring $k$ by generation for the network model (Poisson, mean degree 8, transmission probability 30%), its no-competition control (same contacts and infectious periods, every contact susceptible) and branching processes with fixed $R$ or $R$ matched to the network's early mean offspring, with intrinsic dispersion of infectiousness $k_{\mathrm{int}} = \infty$ (identical hosts), 2, 0.5 and 0.2. Bars are 95% profile-likelihood intervals. Faded points indicate Poisson-boundary fits; other points at the upper tick are finite estimates of 1,000 or more. Table S7 compares the means, variances, fractions with zero offspring, shares of transmission and dispersion estimates.

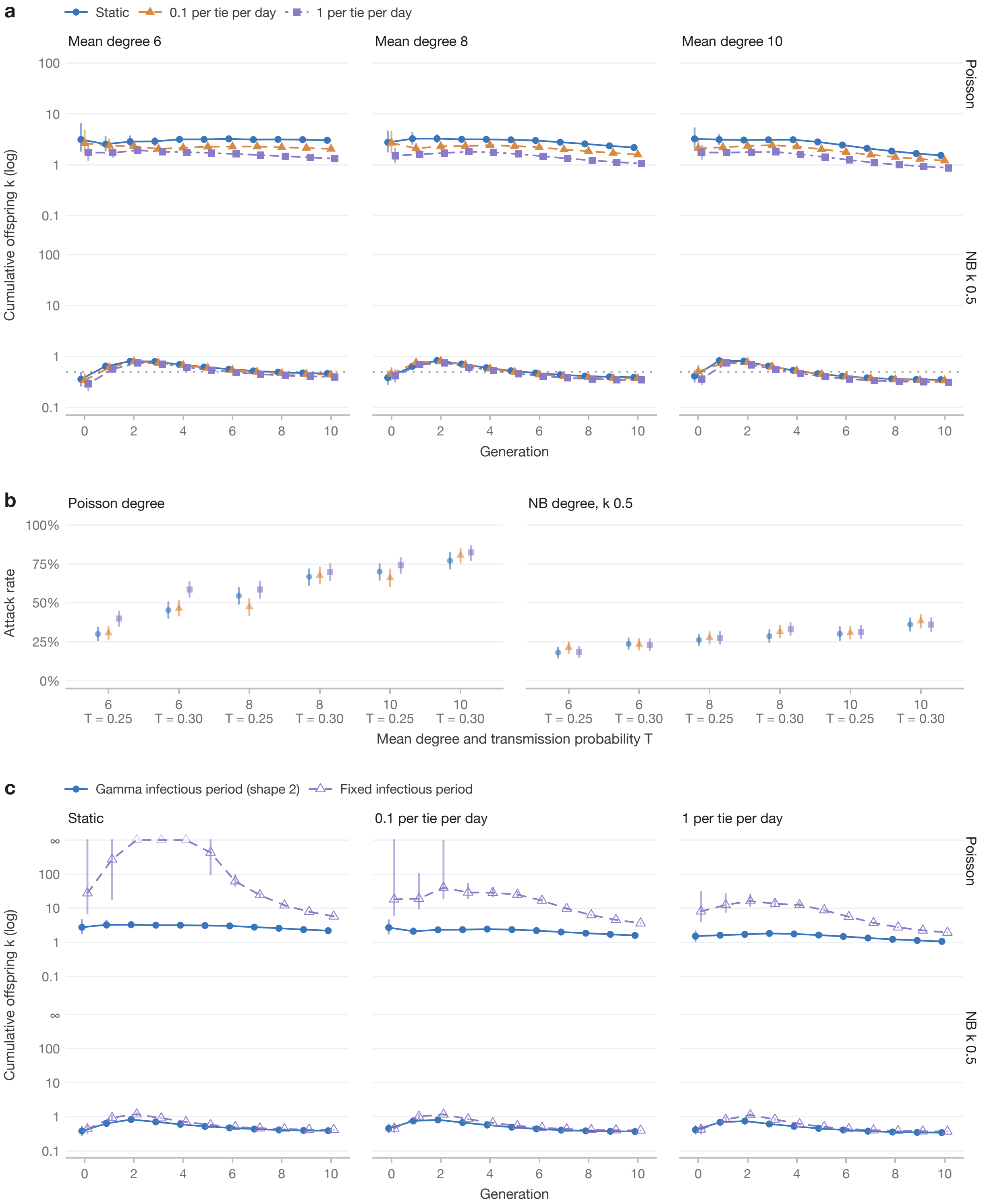



**Figure S7 Realistic transmission across settings.** Continuous-time model on networks of 10,000 hosts, 20 graphs $\times$ 10 outbreaks per condition. (a) Cumulative offspring $k$ by generation on Poisson (top) and negative binomial (degree dispersion 0.5, dotted line; bottom) networks with mean degree 6, 8 and 10 and a transmission probability of 30%, with tie turnover of 0, 0.1 and 1 per tie per day. (b) Attack rates for each mean degree and transmission probability (25% or 30%) and turnover rate (95% bootstrap intervals). (c) Cumulative $k$ by generation with gamma-distributed or fixed infectious periods of the same mean (mean degree 8, transmission probability 30%). Bars are 95% profile-likelihood intervals; points on the $\infty$ line are fits at the Poisson boundary.

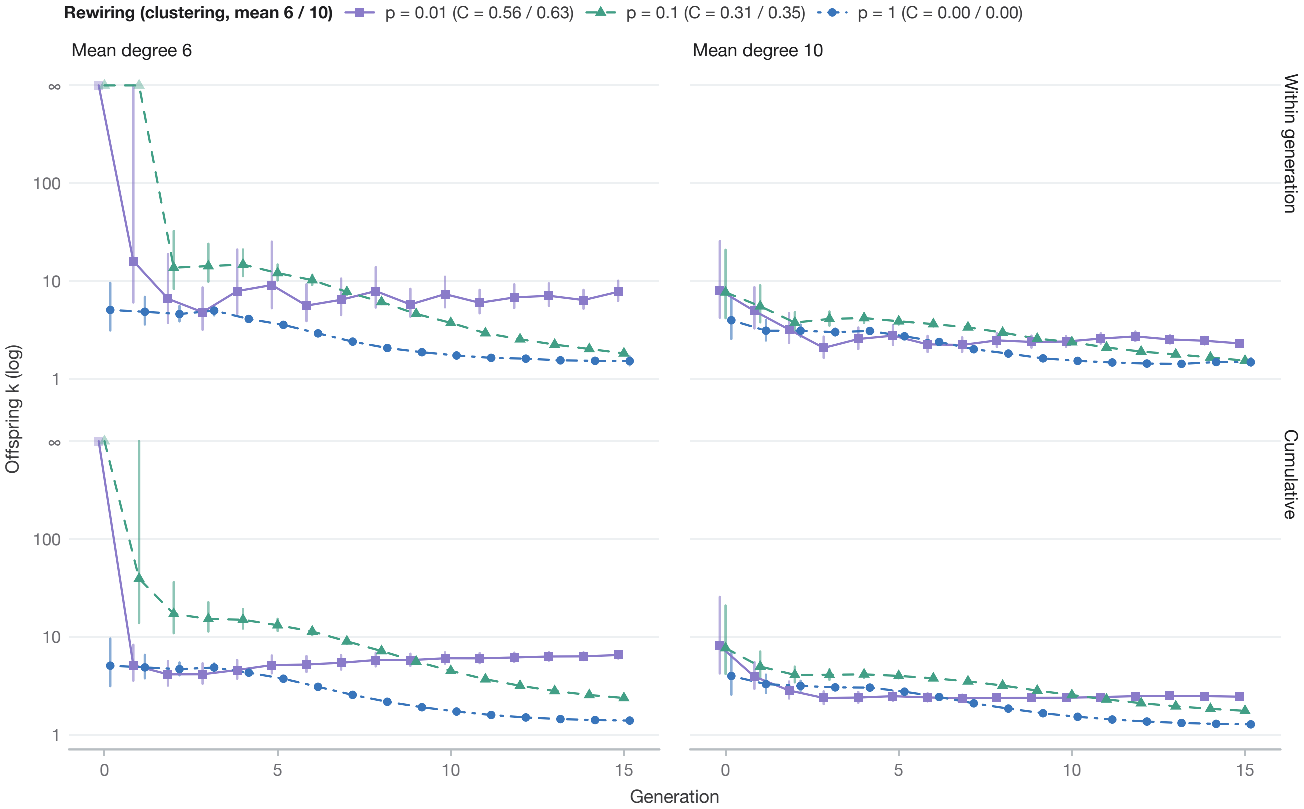


**Figure S8 Clustering.** Within-generation and cumulative offspring $k$ by generation on small-world networks of 10,000 hosts with mean degree 6 and 10 and rewiring probability 0.01, 0.1 and 1 (clustering coefficients in the key), in the continuous-time model with per-contact transmission set on every network so that the configuration-model $R_0$ is 3. Bars are 95% profile-likelihood intervals. Highly clustered networks, which have nearly uniform degree, gave less overdispersed offspring in later generations.

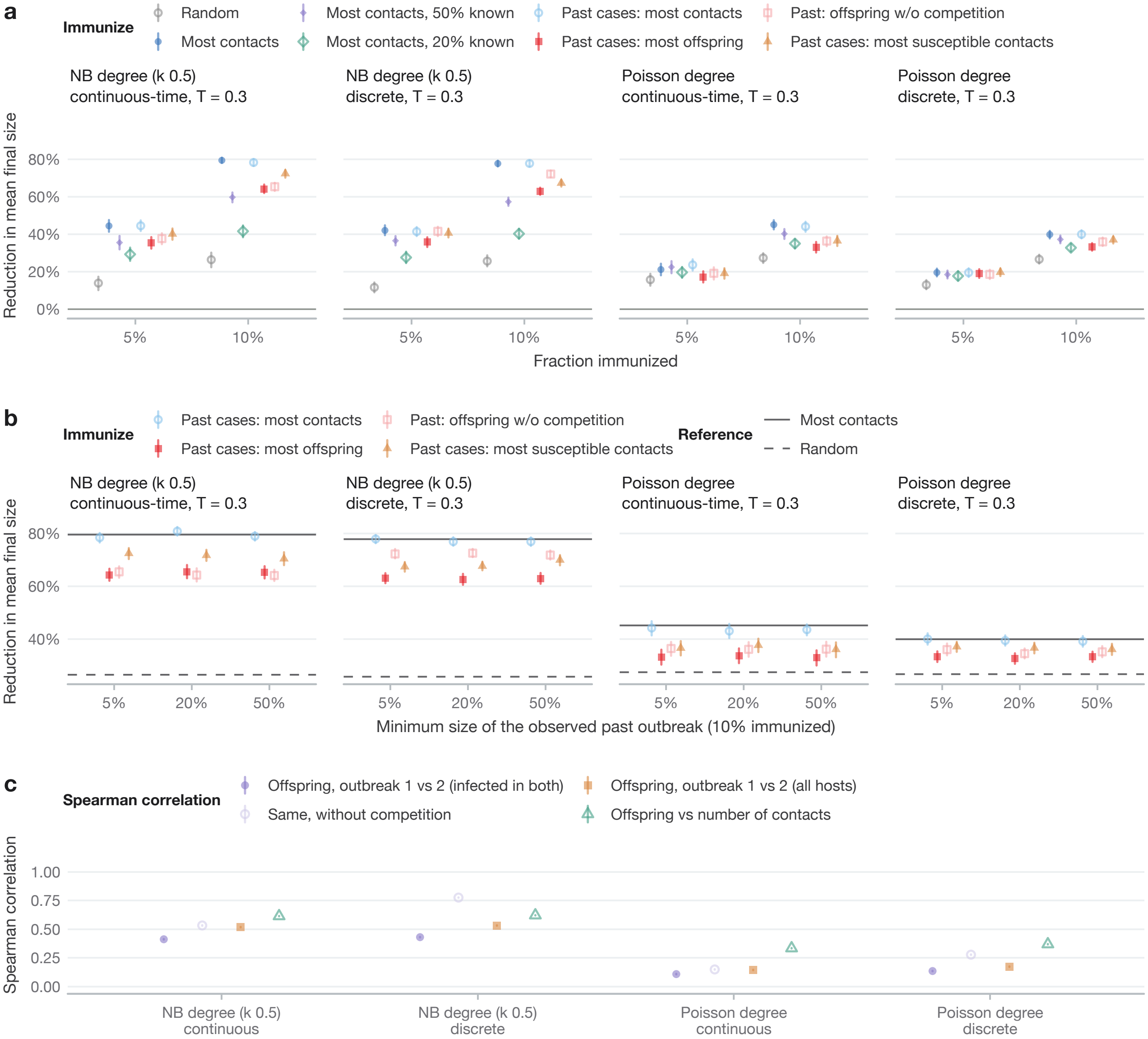


**Figure S9 Targeting past superspreaders.** (a) Reduction in mean final size after immunizing 5% or 10% of hosts at random; by number of contacts, known for all hosts or for a random 50% or 20%; or, among hosts infected in a previous outbreak (which infected at least 5% of hosts), by number of contacts, number of secondary cases, secondary cases without competition or number of susceptible contacts, for continuous- and discrete-time models on negative binomial and Poisson networks (mean degree 8). (b) Strategies based on the previous outbreak by its minimum size (lines, immunization by contacts and at random). (c) Spearman correlation of a host's offspring in two independent outbreaks on the same network, among hosts infected in both and among all hosts, the same for the no-competition counterfactual, and between offspring and degree. Each evaluation outbreak starts in a fully susceptible population apart from immunized hosts. Bars are 95% bootstrap intervals across networks.

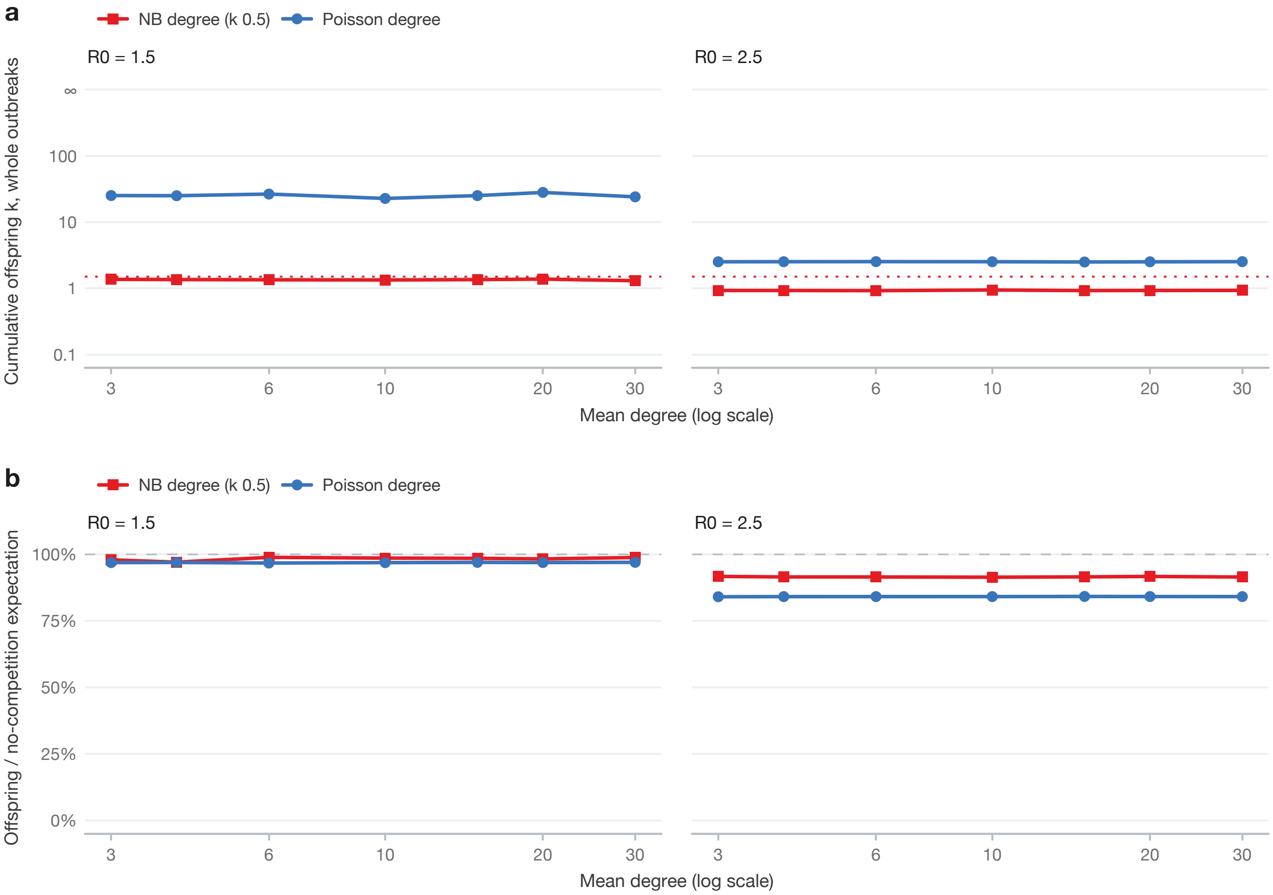


**Figure S10 Offspring dispersion at a fixed basic reproduction number with different numbers of contacts.** Discrete-generation model on Poisson and negative binomial (degree dispersion 0.5) networks of 10,000 hosts with mean degree 3 to 30, with the per-contact transmission probability set on every network so that $R_0 = 1.5$ or 2.5. (a) Cumulative offspring $k$ over whole outbreaks (bars, 95% profile-likelihood intervals); without competition, offspring would be Poisson on Poisson networks and have $k = 1.5$ on negative binomial networks (dotted line). (b) Offspring as a share of the number expected without competition (transmission probability times susceptible contacts when infectious).

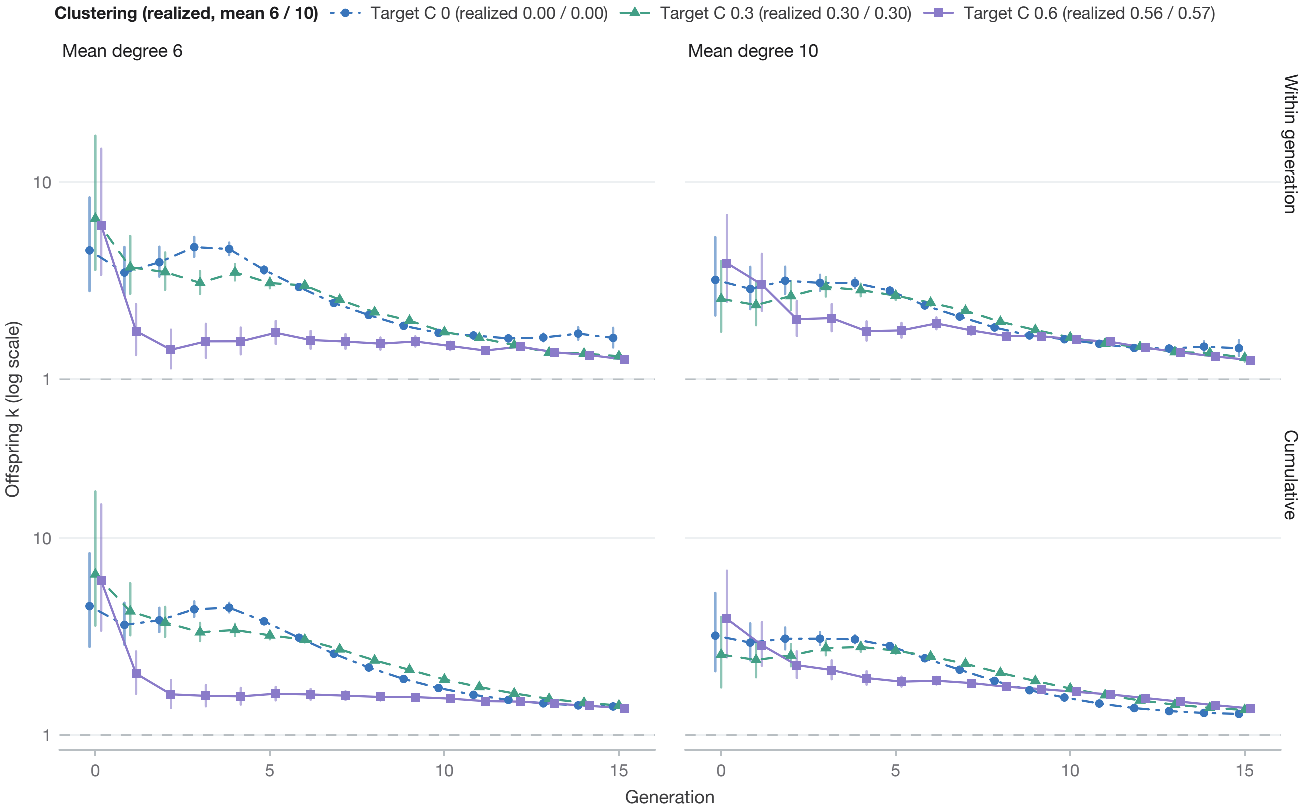


**Figure S11 Clustering with a fixed degree sequence.** Within-generation (top) and cumulative (bottom) offspring dispersion $k$ in the continuous-time model on Poisson-degree networks of 10,000 hosts whose clustering was raised by degree-preserving, triangle-closing edge swaps, so that clustering changes while every host keeps its number of contacts; per-contact transmission set so that $R_0 = 3$. Grey dashed line, $k = 1$.

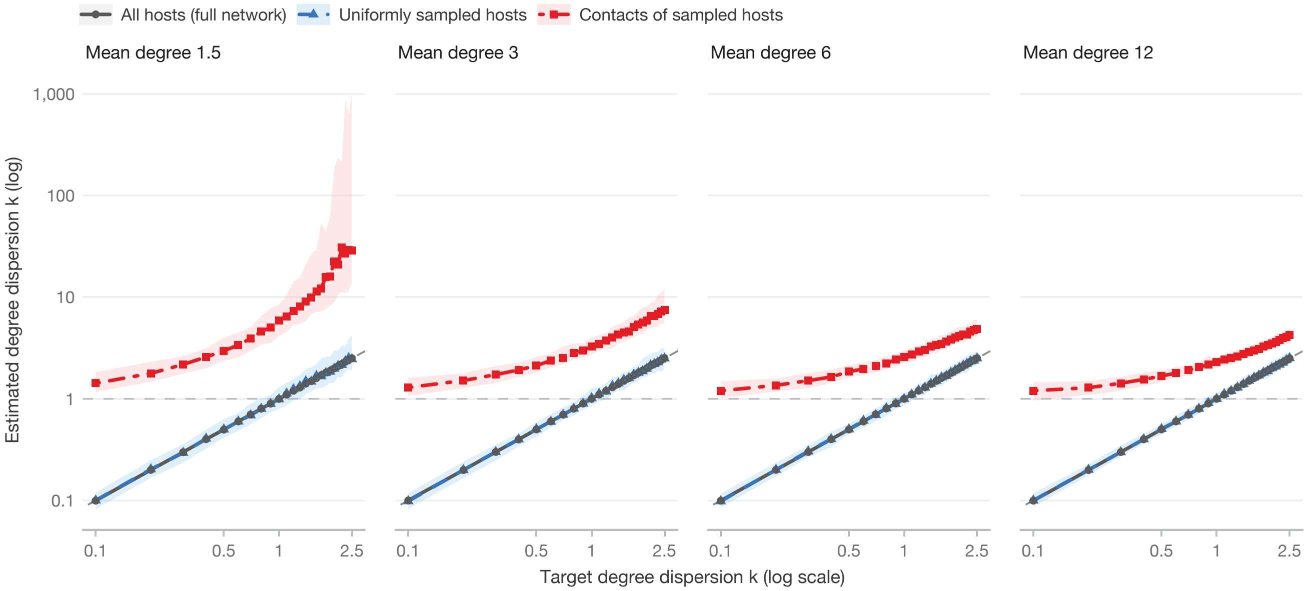



**Figure S12 Sampling cases through contacts.** Estimates of degree dispersion from all hosts, from uniformly sampled hosts and from one random contact of each sampled host, on negative binomial networks with dispersion 0.1 to 2.5. Random samples recover the degree dispersion; contacts of sampled hosts do not, because they are biased towards well-connected hosts[120;121]. Bands, 2.5–97.5% of estimates across networks; dashed diagonal, equality; grey dashed line, $k = 1$.

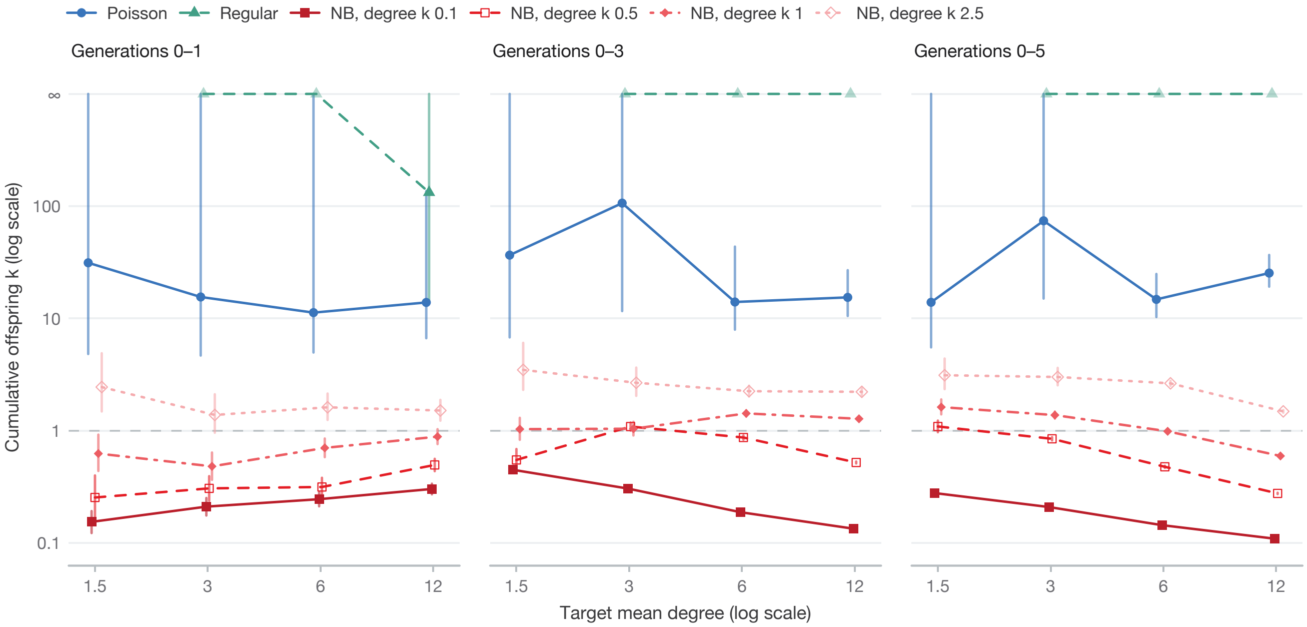



**Figure S13 Partially immune populations.** As main text Fig. 2b–d, in populations whose immunity was generated by ten preceding epidemics on the same network, each followed by return of a random 10% of immune hosts to susceptibility. Grey dashed line, $k = 1$.

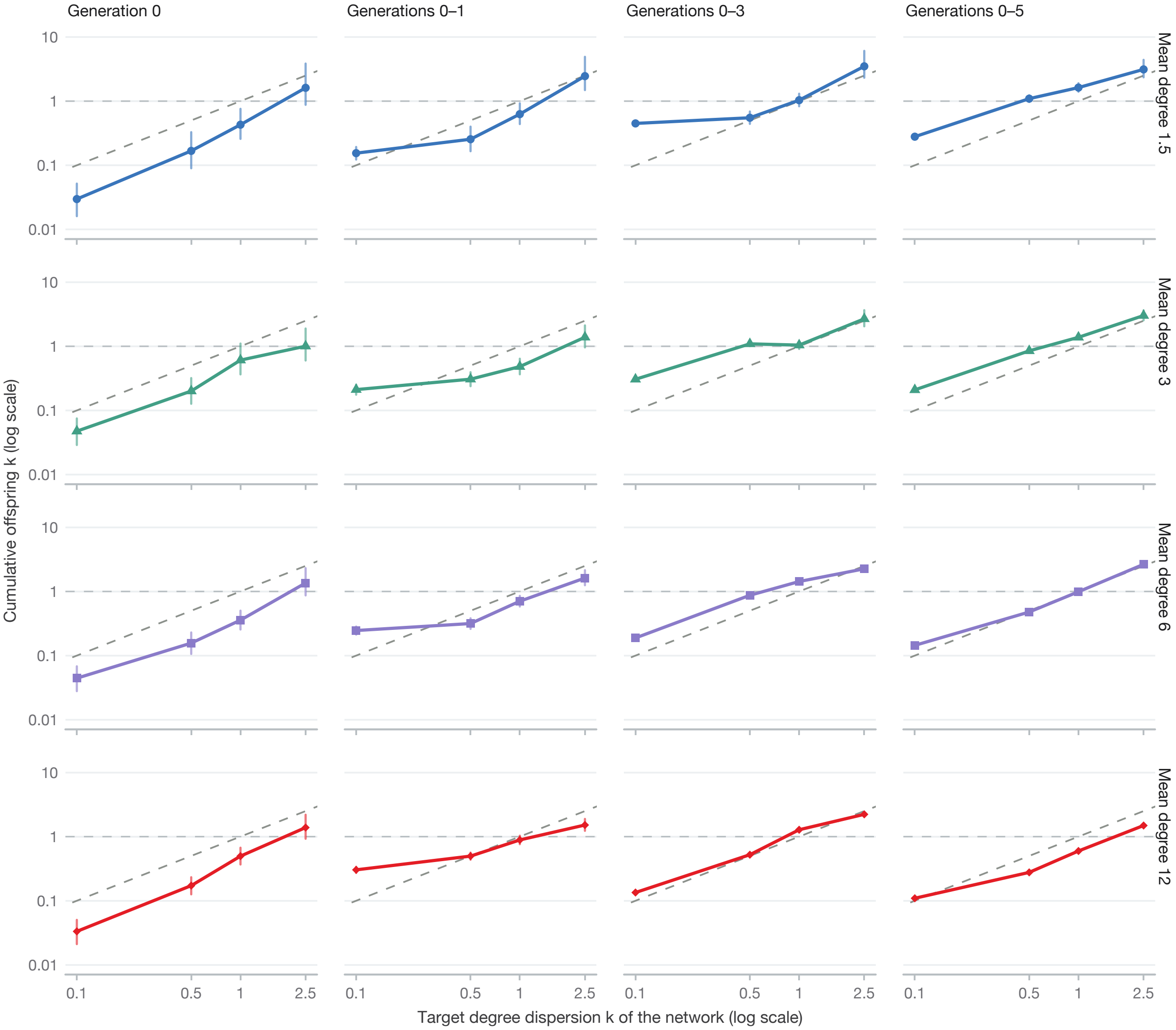



**Figure S14 Offspring and contact dispersion in partially immune populations.** As main text Fig. 4, in partially immune populations generated as in Supplementary Fig. S13. Dashed diagonal, equality; grey dashed line, $k = 1$.

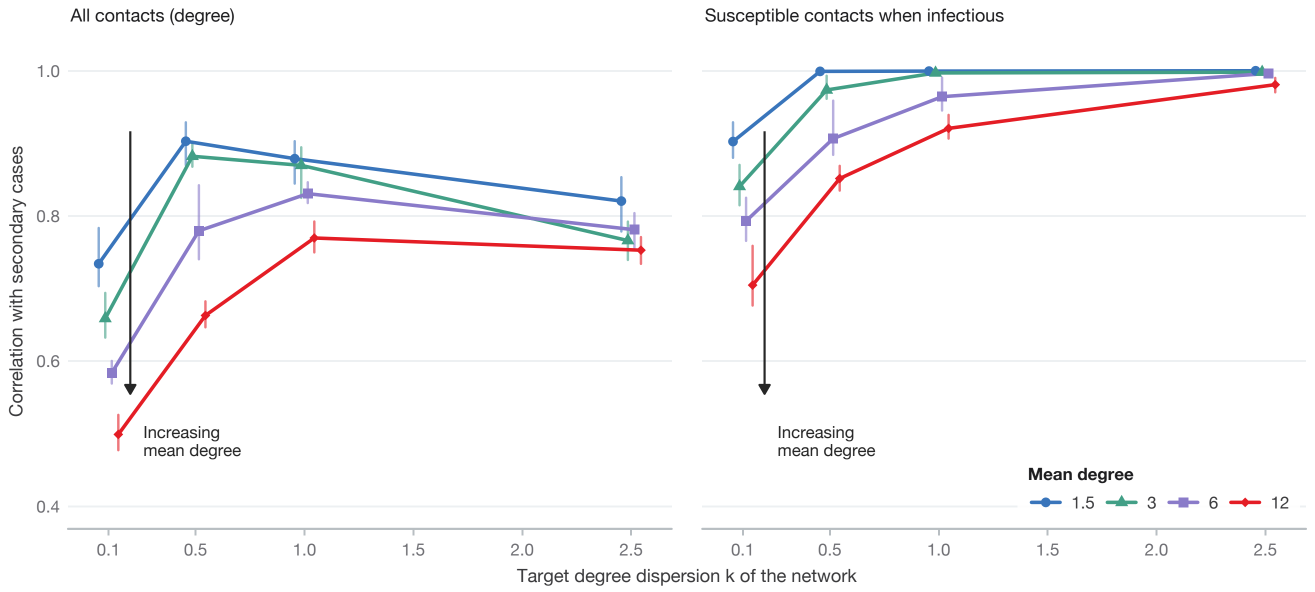


**Figure S15 Susceptible contacts and secondary cases in partially immune populations.** As main text Fig. 5c, in partially immune populations generated as in Supplementary Fig. S13: correlation between a case's number of secondary cases and either its total number of contacts (left) or its number of susceptible contacts when it became infectious (right).

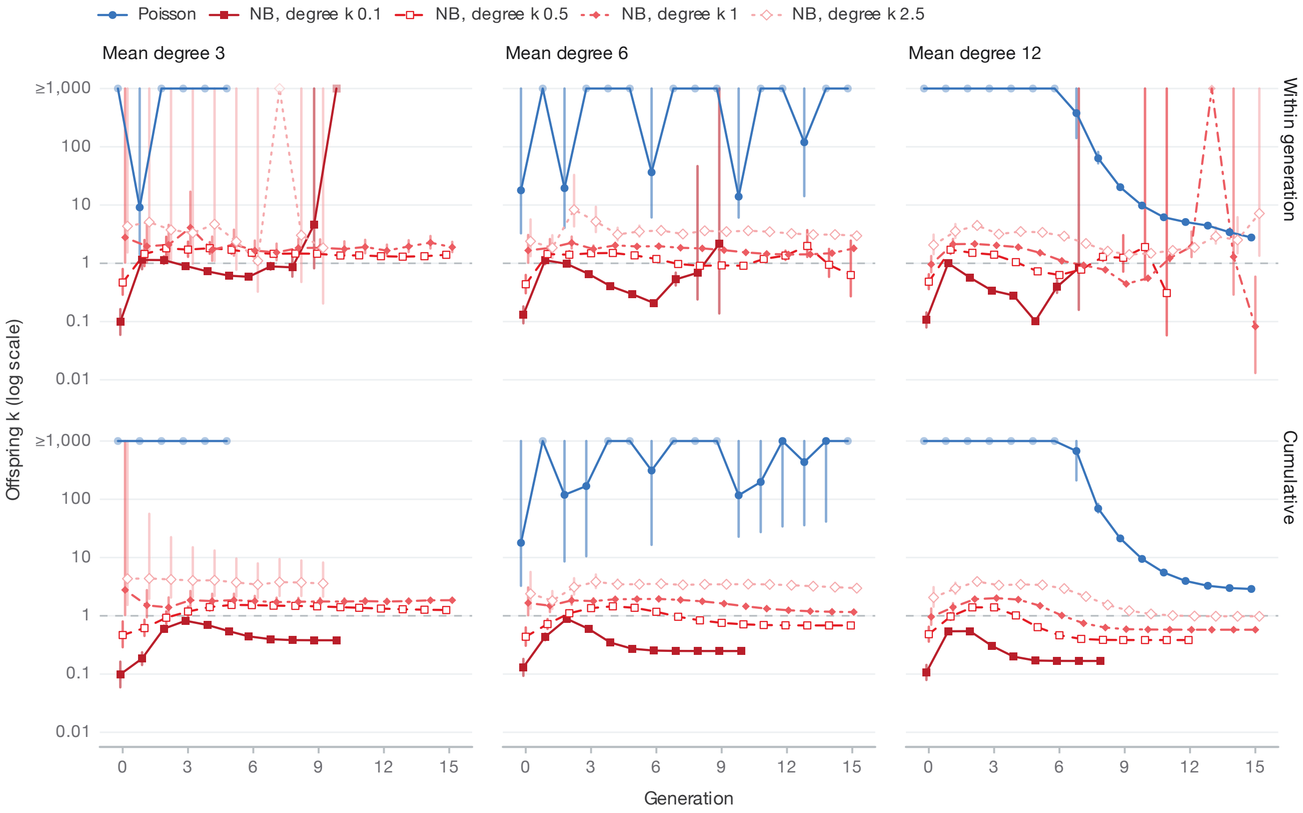



**Figure S16 Offspring dispersion on larger networks with partial transmission.** Within-generation (top) and cumulative (bottom) offspring dispersion $k$ in the discrete-generation model on networks of 20,000 hosts. Per-contact transmission probability was 0.2. We used Poisson and negative binomial degree distributions with mean degrees of 3, 6 and 12. Bars show 95% profile-likelihood intervals, faded points mark fits at the Poisson boundary, and the dashed line marks $k = 1$. Finite values and interval limits at or above 1,000 are shown at the upper plotting limit. On Poisson networks with mean degree 12, cumulative $k$ was at the Poisson boundary through generation 6 and fell to 2.89 (95% CI 2.87–2.91) through generation 15.

### 4 Outbreaks analysed

**Table S6 Outbreaks analysed.** OT, OutbreakTrees. LS, legacy contact-tracing series. CT, reconstructed transmission links. FT, published network transcribed for this study. SR, source reconstruction from published counts or links. Generation zero is the first reported generation.

| Panel | Pathogen | Place | Year | Data | Cases | Gen. | Source |
|---|---|---|---|---|---:|---:|---|
| S1 | Smallpox | New York City | 1947 | OT | 12 | 2 | Weinstein 1947[10] |
| S1 | Smallpox | Kuwait | 1967 | OT | 33 | 4 | Arita 1970[11] |
| Fig. 1A | Smallpox | Tilburg | 1951 | OT | 50 | 5 | Soetens 2018[122] |
| Fig. 1B | Mpox | Zaire | – | SR | 209 | 4 | Jezek 1987[4] |
| S1 | Measles | Waltham, MA | – | CT | 25 | 6 | Nkowane 1987[12] |
| S1 | Measles | South Australia | 2000 | OT | 4 | 2 | Holland 2000[13] |
| S1 | Measles | Sydney | 2000 | OT | 5 | 2 | SESPHU 2001[14] |
| S1 | Measles | Adelaide | 2003 | OT | 22 | 4 | Fielding 2005[15] |
| S1 | Measles | USA | – | LS | 7 | 2 | Chen 2010[16] |
| S1 | Measles | Australia | 2010 | OT | 9 | 3 | Beard 2011[17] |
| S1 | Measles | Osaka | 2016 | OT | 49 | 3 | Nishiura 2017[18] |
| S1 | Measles | Yamagata | 2017 | OT | 57 | 3 | Komabayashi 2018[19] |
| S1 | Measles | Japan & Taiwan | 2018 | OT | 14 | 1 | Shimizu 2018[20] |
| S1 | Measles | Hong Kong | 2019 | OT | 32 | 2 | Wong 2020[21] |
| S1 | Rubella | Kauai | 1970-1 | OT | 21 | 1 | Hattis 1973[22] |
| S1 | Chickenpox | Shetland Islands | 1954 | OT | 9 | 6 | Hope Simpson 1954[23] |
| S1 | Chickenpox | UK | 2017 | OT | 4 | 1 | Zhang 2020[24] |
| S1 | Pertussis | UK | 2009 | OT | 7 | 5 | Baugh 2010[25] |
| S1 | Pertussis | Busan | 2024 | FT | 47 | 5 | Cho 2025[3] |
| S1 | Tuberculosis | San Francisco | 1990 | OT | 21 | 2 | Small 1994[26] |
| S1 | Tuberculosis | Nepal | 2020 | OT | 2 | 1 | Sanchez-Codez 2020[27] |
| Fig. 1C | Influenza | Pennsylvania | 2009 | OT | 286 | 26 | Cauchemez 2011[123] |
| S1 | Influenza | London | 2009 | OT | 33 | 5 | Hens 2012[28] |
| S1 | Influenza | Wuxi | 2013 | OT | 2 | 1 | Qi 2013[29] |
| S1 | Influenza | Quzhou | 2015 | OT | 2 | 1 | Fang 2015[30] |
| S1 | Influenza | Beijing | 2009 | OT | 40 | 5 | Zhang 2016[31] |
| S1 | Influenza | Gothenburg | 2016 | OT | 16 | 3 | Sansone 2020[32] |
| Fig. 1D | SARS | Singapore | 2003 | OT | 172 | 6 | CDC 2003[124] |
| S1 | SARS | Beijing | 2003 | OT | 70 | 3 | Shen 2004[33] |
| S1 | SARS | Tianjin | 2003 | OT | 81 | 3 | Wang 2006[34] |
| S1 | MERS | Al-Hasa | 2013 | OT | 24 | 4 | Assiri 2013[35] |
| S1 | MERS | UK | 2013 | OT | 3 | 1 | HPA 2013[36] |
| S1 | MERS | France | 2013 | OT | 2 | 1 | Mailles 2013[37] |
| S1 | MERS | Abu Dhabi 2014 | 2014 | OT | 24 | 3 | Hunter 2016[38] |
| S1 | MERS | Abu Dhabi 2013 | 2013 | OT | 5 | 1 | Hunter 2016[38] |
| S1 | MERS | South Korea | 2015 | OT | 186 | 3 | Zhang 2017[39] |
| S1 | MERS | Wadi Aldwasir | 2019 | OT | 49 | 3 | WHO 2019[40] |
| S1 | MERS | Riyadh | 2015 | OT | 23 | 5 | Barry 2020[41] |
| Fig. 1E | COVID-19 | China (pooled) | – | CT | 2050 | 5 | Xu 2020[2] |
| S1 | COVID-19 | Hong Kong | 2020 | OT | 232 | 3 | Adam 2020[42] |

**Table S6** Outbreaks analysed (continued).

| Panel | Pathogen | Place | Year | Data | Cases | Gen. | Source |
|---|---|---|---|---|---|---|---|
| S1 | COVID-19 | Guangzhou | 2020 | OT | 163 | 3 | Jing 2020[43] |
| S1 | COVID-19 | Romania | 2020 | OT | 112 | 3 | Hâncean 2020[44] |
| S1 | COVID-19 | Cheonan | 2020 | OT | 111 | 3 | Jang 2020[45] |
| S1 | COVID-19 | Ohio | 2020 | OT | 92 | 3 | Media 2020[46] |
| S1 | COVID-19 | India | 2020 | OT | 73 | 1 | Singh 2020[47] |
| S1 | COVID-19 | Pleven | 2020 | OT | 59 | 1 | Media 2020[48] |
| S1 | COVID-19 | Skagit County | 2020 | OT | 53 | 1 | Hamner 2020[49] |
| S1 | COVID-19 | China | 2020 | OT | 51 | 2 | Qiu 2020[50] |
| S1 | COVID-19 | Munich | 2020 | OT | 27 | 2 | Hijnen 2020[51] |
| S1 | COVID-19 | China | 2020 | OT | 25 | 1 | Cai 2020[52] |
| S1 | COVID-19 | China | 2020 | OT | 25 | 2 | Media 2020[53] |
| S1 | COVID-19 | Tianjin | 2020 | OT | 24 | 2 | Liu 2020[54] |
| S1 | COVID-19 | Chongqing | 2020 | OT | 20 | 2 | Zhao 2020[55] |
| S1 | COVID-19 | South Korea | 2020 | OT | 18 | 2 | Ki 2020[56] |
| S1 | COVID-19 | Bavaria | 2020 | OT | 17 | 4 | Böhmer 2020[57] |
| S1 | COVID-19 | Berlin | 2020 | OT | 17 | 1 | Media 2020[58] |
| S1 | COVID-19 | Ischgl | 2020 | OT | 16 | 1 | Media 2020[59] |
| S1 | COVID-19 | Chicago | 2020 | OT | 16 | 3 | Ghinai 2020[60] |
| S1 | COVID-19 | Codogno | 2020 | OT | 14 | 1 | Media 2020[61] |
| S1 | COVID-19 | France | 2020 | OT | 13 | 2 | Danis 2020[62] |
| S1 | COVID-19 | Dongyang | 2020 | OT | 12 | 3 | Li 2020[63] |
| S1 | COVID-19 | Lom | 2020 | OT | 11 | 1 | Media 2020[64] |
| S1 | COVID-19 | Ningbo | 2020 | OT | 11 | 2 | Media 2020[65] |
| S1 | COVID-19 | Jinan | 2020 | OT | 9 | 1 | Su 2020[66] |
| S1 | COVID-19 | Zhoushan | 2020 | OT | 7 | 2 | Liu 2020[67] |
| S1 | COVID-19 | Taiwan | 2020 | OT | 7 | 1 | Lai 2020[68] |
| S1 | COVID-19 | Vinh Phuc | 2020 | OT | 7 | 2 | Thanh 2020[69] |
| S1 | COVID-19 | Chengdu | 2020 | OT | 6 | 1 | Luo 2020[70] |
| S1 | COVID-19 | Wuhan | 2020 | OT | 6 | 2 | Cao 2020[71] |
| S1 | COVID-19 | Anyang | 2020 | OT | 6 | 1 | Bai 2020[72] |
| S1 | COVID-19 | Zhoushan | 2020 | OT | 6 | 2 | Tong 2020[73] |
| S1 | COVID-19 | Wuhan | 2019 | OT | 5 | 1 | Li 2020[74] |
| S1 | COVID-19 | Wuxi City | 2020 | OT | 5 | 1 | Li 2020[75] |
| S1 | COVID-19 | Beijing | 2020 | OT | 5 | 2 | Zhang 2020[76] |
| S1 | COVID-19 | Goyang | 2020 | OT | 5 | 2 | Lim 2020[77] |
| S1 | COVID-19 | New South Wales | 2020 | OT | 4 | 1 | Media 2020[78] |
| S1 | COVID-19 | Nanjing | 2020 | OT | 4 | 1 | Hu 2020[79] |
| S1 | COVID-19 | Beijing | 2020 | OT | 4 | 1 | Ji 2020[80] |
| S1 | COVID-19 | Seoul | 2020 | OT | 4 | 1 | Media 2020[81] |
| S1 | COVID-19 | Singapore | 2020 | OT | 4 | 1 | Kam 2020[82] |
| S1 | COVID-19 | Coquitlam | 2020 | OT | 3 | 1 | Media 2020[83] |
| S1 | COVID-19 | Ireland | 2020 | OT | 3 | 1 | Heavey 2020[84] |
| S1 | COVID-19 | South Korea | 2020 | OT | 3 | 2 | Park 2020[85] |
| S1 | COVID-19 | Malaysia | 2020 | OT | 3 | 1 | Media 2020[86] |

**Table S6** Outbreaks analysed (continued).

| Panel | Pathogen | Place | Year | Data | Cases | Gen. | Source |
| --- | --- | --- | --- | --- | ---: | ---: | --- |
| S1 | COVID-19 | Berrien Springs | 2020 | OT | 3 | 1 | Media 2020[87] |
| S1 | COVID-19 | Nha Trang | 2020 | OT | 3 | 1 | Phan 2020[88] |
| S1 | COVID-19 | Son Loi | 2020 | OT | 3 | 1 | Media 2020[89] |
| S1 | COVID-19 | Son Loi | 2020 | OT | 3 | 2 | Le 2020[90] |
| S1 | COVID-19 | Bangladesh | 2020 | OT | 2 | 1 | Khan 2020[91] |
| S1 | COVID-19 | Wuhan | 2020 | OT | 2 | 1 | Huang 2020[92] |
| S1 | COVID-19 | Jinan | 2020 | OT | 2 | 1 | Ma 2020[93] |
| S1 | COVID-19 | Hong Kong | 2020 | OT | 2 | 1 | Media 2020[94] |
| S1 | COVID-19 | Ardabil | 2020 | OT | 2 | 1 | Ghobadi 2020[95] |
| S1 | COVID-19 | Uppsala | 2020 | OT | 2 | 1 | Nissen 2020[96] |
| S1 | COVID-19 | Taiwan | 2020 | OT | 2 | 1 | Liu 2020[97] |
| S1 | COVID-19 | Taiwan | 2020 | OT | 2 | 1 | Media 2020[98] |
| S1 | COVID-19 | Fulton County | 2020 | OT | 2 | 1 | Media 2020[99] |
| S1 | COVID-19 | London | 2020 | OT | 23 | 2 | Rickman 2021[100] |
| S1 | COVID-19 | Atlanta | 2020 | OT | 5 | 2 | Dantes 2021[101] |
| S1 | COVID-19 | Ankara | 2020 | OT | 2 | 1 | Uyaroğlu 2021[102] |
| S1 | Adenovirus | Jilin | 2018 | OT | 80 | 3 | Guo 2020[103] |
| S1 | Pneumonic plague | Madagascar | 1957 | OT | 41 | 7 | Nishiura 2006[104] |
| S1 | Pneumonic plague | Mukden | 1946 | OT | 38 | 5 | Nishiura 2006[104] |
| S1 | Ebola | Gulu | 2000 | OT | 27 | 3 | Francesconi 2003[105] |
| S1 | Ebola | Etoumbi | 2005 | OT | 12 | 2 | Nkoghe 2011[106] |
| S1 | Ebola | Nigeria | 2014 | OT | 20 | 3 | Fasina 2014[107] |
| Fig. 1F | Ebola | Conakry | 2014 | OT | 152 | 9 | Faye 2015[125] |
| S1 | Ebola | Sierra Leone | 2014 | OT | 40 | 7 | Ajelli 2015[108] |
| S1 | Ebola | N’Zérékoré | 2014 | OT | 109 | 6 | Valencia 2017[109] |
| S1 | Ebola | Liberia | 2015 | OT | 9 | 4 | Dokubo 2018[110] |
| S1 | Nipah | Faridpur | 2004 | OT | 34 | 4 | Gurley 2007[111] |
| S1 | Nipah | Bangladesh | 2001-14 | OT | 60 | 1 | Nikolay 2019[112] |
| S1 | Nipah | Kerala | 2018 | OT | 23 | 2 | Pallivalappil 2020[113] |
| S1 | Hantavirus | Argentina | – | SR | 16 | 3 | Wells 1997[5] |
| S1 | Hepatitis A | Italy | 1982 | OT | 50 | 6 | Greco 1986[114] |
| S1 | Hepatitis A | China | 2011 | OT | 32 | 6 | Zhang 2018[115] |
| S1 | Norovirus | Netherlands | 2008 | OT | 45 | 9 | Heijne 2012[116] |
| S1 | Norovirus | Rotterdam | 2009-10 | OT | 17 | 6 | Sukhrie 2012[117] |
| S1 | Norovirus | Netherlands | 2005-07 | OT | 101 | 14 | Teunis 2013[118] |
| S1 | HIV | Unresolved | – | LS | 4 | 1 | Taylor 2007[119] |

### 5 Offspring distributions in the network and control simulations

**Table S7 Offspring distributions through generation 8.** Cases pooled across 200 outbreaks per condition on Poisson networks with mean degree 8 and per-contact transmission probability 30%, and in the corresponding controls. The top 20% share is the percentage of all secondary infections attributed to the fifth of cases with the most offspring.

| Model | Cases | Mean | Variance | % zero | % by top 20% | Cumulative $k$ (95% CI) |
|---|---:|---:|---:|---:|---:|---|
| Network, identical hosts | 197,626 | 1.65 | 2.70 | 28 | 51 | 2.52 (2.47–2.56) |
| No competition, identical hosts | 403,347 | 2.40 | 4.13 | 18 | 46 | 3.10 (3.07–3.14) |
| Network, identical hosts, fixed period | 250,821 | 1.73 | 1.98 | 20 | 45 | 11.71 (11.20–12.26) |
| No competition, identical hosts, fixed period | 379,124 | 2.40 | 2.40 | 9 | 39 | $\infty$ |
| Network, $k_{\mathrm{int}} = 2$ | 141,629 | 1.66 | 3.46 | 33 | 56 | 1.45 (1.43–1.47) |
| No competition, $k_{\mathrm{int}} = 2$ | 207,653 | 2.20 | 5.05 | 26 | 53 | 1.58 (1.56–1.60) |
| Branching, $k_{\mathrm{int}} = 2$, fixed $R$ | 404,462 | 2.40 | 5.26 | 21 | 50 | 2.00 (1.98–2.02) |
| Branching, $k_{\mathrm{int}} = 2$, matched $R$ | 214,125 | 2.26 | 4.83 | 22 | 51 | 1.99 (1.97–2.01) |
